# Connectome-wide dysconnectivity signature generalizes across populations but is not specific to major depressive disorder

**DOI:** 10.64898/2026.11.30.26369168

**Authors:** Mehmet Akif Şakiroğlu, Yusuf Çiçek, Murat Can Çelik, Ali Tarık Altunç, Doğukan Aslan, DIRECT Consortium, Halil Aziz Velioğlu

## Abstract

Polyconnectomic scores (PCS) quantify how closely an individual’s brain connectivity resembles a map of a disorder’s alterations. A PCS for major depressive disorder (MDD) distinguished patients from controls and correlated with self-reported severity, but its generalizability and specificity remain open. This cross-sectional study tested the reference MDD map in an independent Chinese multisite cohort (1,641 patients, 1,339 controls). PCS_MDD_ was higher in patients (*z* = 6.49), had an incremental pseudo-*R*^2^ of 1.05% and outperformed its shuffled versions (permutation *P* = 0.014). It was elevated in first-episode drug-naive patients, depending on preprocessing, but not significantly associated with clinician-rated severity (*r* = 0.039, *P* = 0.234). PCS_MDD_ was elevated in schizophrenia (*z* = 4.07) and bipolar disorder (*z* = 2.53), and scores for these and for three neurodegenerative disorders (negative controls) distinguished patients with MDD from controls. The score generalizes across populations but may reflect signal shared across disorders.

## Introduction

Major depressive disorder (MDD), a leading cause of disability worldwide^1^, is associated with altered resting-state functional connectivity of large-scale brain networks^2^, yet the reported alterations are small and inconsistent. Their direction and location vary across studies, so that within the default mode network alone hyperconnectivity^2^, reduced connectivity confined to recurrent MDD^3^ and no difference^4^ have been reported. Even in a large cohort, the distributions of patients and controls overlapped by 87% to 95% for the largest single-measure differences across imaging modalities, and classification accuracy was 54% to 56%^5^. More generally, brain-wide associations with psychopathology are small, and their reproducible estimation requires samples of thousands of individuals^6^.

Polyconnectomic scores (PCS), introduced by Libedinsky et al.^7^, address small effects by aggregation. By analogy with polygenic scores, a PCS averages an individual’s connectivity, with each connection weighted by the case–control difference reported for a disorder, so that higher scores indicate a connectome that more closely resembles the pattern of that disorder. Maps of such differences have been published for eight neuropsychiatric and three neurodegenerative disorders^7^. In a recent application to MDD, Gruber et al.^8^ showed that a map derived in a Japanese cohort distinguished patients from controls in a German cohort (the original study). The resulting score (PCS_MDD_) correlated with self-reported symptom severity but not significantly with clinician-rated severity.

Whether these findings hold beyond the cohorts in which they were obtained is unknown. The score was derived in one cohort and tested in one other, and the findings were reported as exploratory pending independent replication^8^. Such replication matters because models built on connectivity lose accuracy in other ethnic groups^9^ and fail for individuals who do not fit the profile the model has learned^10^, and because results from a single neuroimaging data set can change with the analytic choices^11^. Differences in connectivity may also reflect treatment, since an earlier consortium analysis found reduced default mode connectivity only in recurrent MDD and linked it to medication^3^. A stringent test therefore requires patients from another population, some of them not yet treated, data that did not contribute to the map and independent processing.

Even a score that generalizes leaves open what it measures. Meta-analyses show that alterations of functional networks^12^ and of brain structure^13^ overlap across psychiatric disorders, and in line with this overlap a schizophrenia score distinguished patients with MDD from controls about as well as the MDD score itself^8^. Connectivity measures also depend on the global signal in functional magnetic resonance imaging (fMRI), the mean signal across the brain, which varies with head motion, respiration and arousal^14^ and is altered in schizophrenia^15^. Null models that shuffle the weights of a map across connections^16^ show whether the arrangement of those weights carries diagnostic information.

Here we tested the reference MDD map, a meta-analysis of four data sets^7^, in the Phase II sample of the Depression Imaging REsearch ConsorTium (DIRECT), which comprises resting-state fMRI data from 23 sites in China^17^ and includes patients with bipolar disorder and schizophrenia^18^ (Fig. 1). Our primary hypothesis was that PCS_MDD_ is higher in patients with MDD than in healthy controls, and that this difference exceeds the one obtained when the weights of the map are shuffled across connections. We expected the same difference in first-episode drug-naive patients and a higher score with greater symptom severity. We also expected weights derived from DIRECT to distinguish patients from controls at held-out sites, and the scores for bipolar disorder and schizophrenia to be higher in patients with those diagnoses than in controls. These hypotheses and the primary analysis were preregistered before data access (Methods). We then tested the specificity of PCS_MDD_ against the maps of five other disorders, with the three neurodegenerative maps as negative controls.

**Fig. 1.**
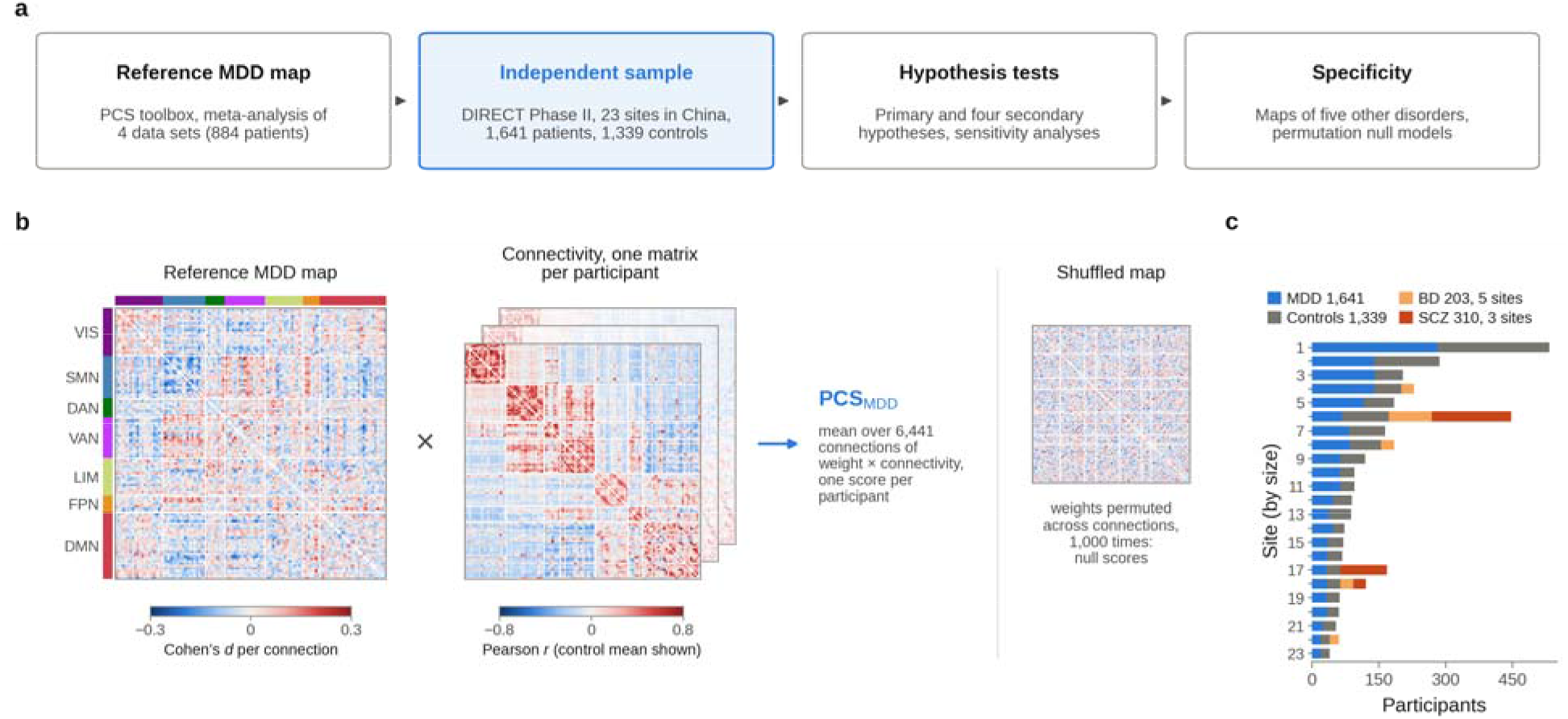
Study design. **a**, Overview of the study. The reference MDD map was tested in an independent sample, first for the hypothesized differences and then for its specificity against the maps of five other disorders. **b**, Computation of the score. The reference map for MDD (left) is multiplied by each participant’s functional connectivity (center; the mean of the control group is shown), and the products are averaged over 6,441 connections. Shuffling the map across connections (right) gives the null scores of the weight-permutation test. Matrices show 114 cortical regions ordered by canonical network (colored bars), with blue for negative and red for positive values. **c**, Participants per site in each group. Sites are numbered by sample size as in Fig. 2d. DAN, dorsal attention; DMN, default mode; FPN, frontoparietal; LIM, limbic; SMN, somatomotor; VAN, ventral attention; VIS, visual.

## Results

### The MDD score generalizes to an independent Chinese cohort

We applied the reference MDD map to 1,641 patients with MDD and 1,339 healthy controls from 23 DIRECT sites (Table 1 and Extended Data Fig. 1). Patients had higher PCS_MDD_ than controls (β = 0.257, *z* = 6.49, *P* < 0.001; Fig. 2a). The difference was also present without global signal regression (GSR; *z* = 6.25, *P* < 0.001; Extended Data Fig. 2a). The score explained 1.05% of the variance in diagnosis beyond covariates (incremental McFadden *R*^2^) and raised the area under the curve (AUC) from 0.607 to 0.625 (Fig. 2b). The score distributions of the two groups overlapped by 91% (Supplementary Table 1). The coefficient was close to that of the original test cohort (β = 0.283; difference *P* = 0.70)^8^. PCS_MDD_ also exceeded versions of itself computed with the weights shuffled across connections (permutation *P* = 0.014; Fig. 2c). The primary hypothesis was thus supported.

**Fig. 2.**
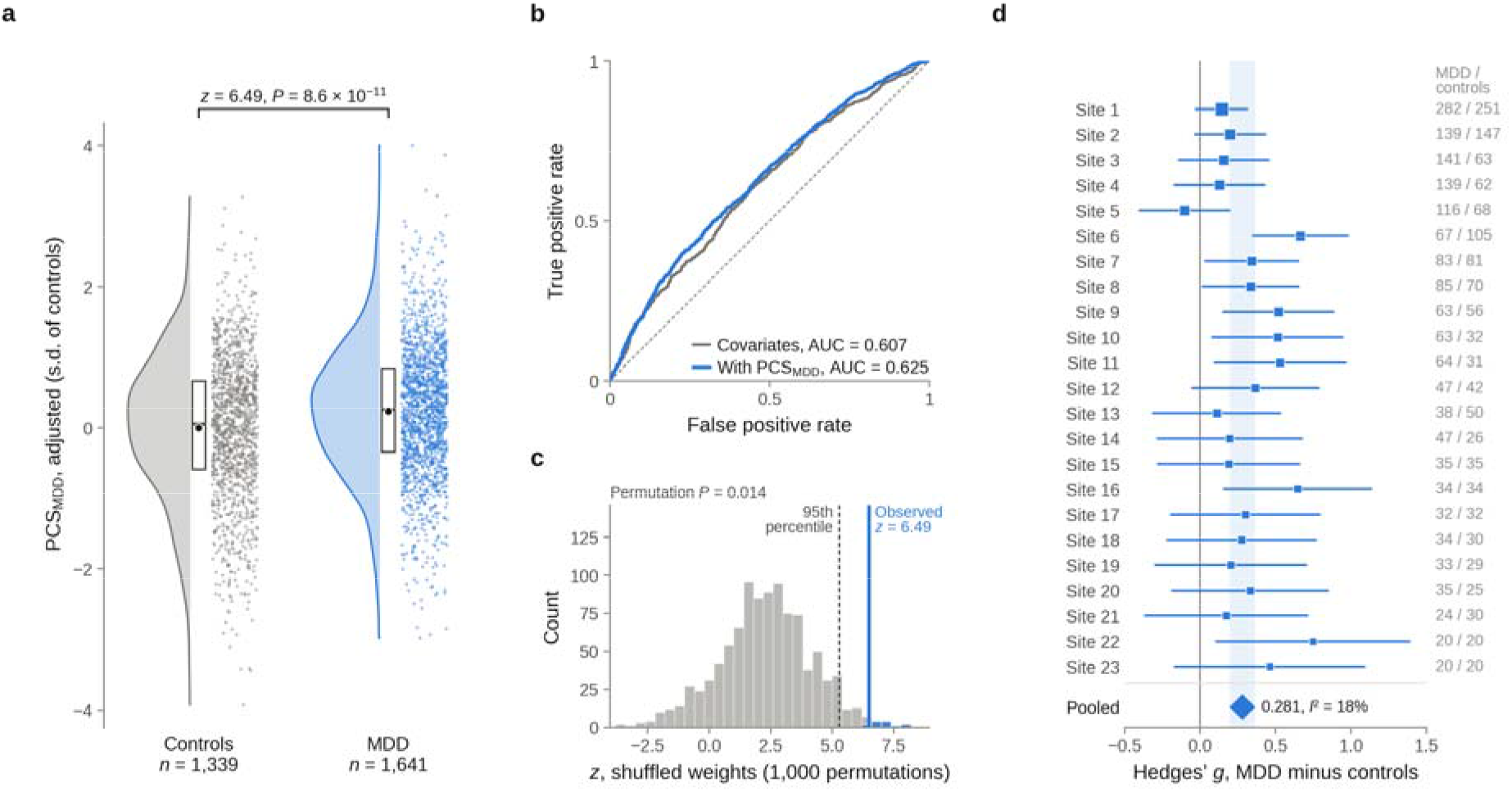
PCS_MDD_ in patients with MDD and controls. **a**, Covariate-adjusted PCS_MDD_ in controls (gray, *n* = 1,339) and patients with MDD (blue, *n* = 1,641), in units of the standard deviation of controls. Half violins show kernel densities over the range of each group, boxes the median and the 25th and 75th percentiles (without whiskers), black dots the means and small dots individual participants. The score was higher in patients (β = 0.257, 95% confidence interval (0.179, 0.335), *z* = 6.49, *P* = 8.6 × 10^−11^; two-sided logistic regression with age, sex, mean framewise displacement, mean DVARS and site as covariates). **b**, Receiver operating characteristic curves of the covariate model (gray, AUC = 0.607) and of the model with PCS_MDD_ (blue, AUC = 0.625). **c**, Weight-permutation test. Gray bars show the *z* values of 1,000 scores computed with weights shuffled across connections, the dashed line their 95th percentile and the blue line the observed *z* (6.49; one-sided permutation *P* = 0.014). Blue bars are the shuffled scores at or above the observed *z*. **d**, Hedges’ *g* of the covariate-adjusted score at each site, with 95% confidence intervals and the numbers of patients and controls. The 23 sites are numbered in order of sample size, and the size of each square reflects its weight in the random-effects meta-analysis. The diamond and the shaded band show the pooled estimate and its 95% confidence interval (*g* = 0.281, 95% confidence interval (0.196, 0.366); *I*^2^ = 18%).

**Table 1.** Characteristics of the analysis sample.

|  | **MDD** | **Controls** | **Bipolar disorder** | **Schizophrenia** |
|---|---|---|---|---|
| Participants, *n* | 1,641 | 1,339 | 203 | 310 |
| Sites, *n* | 23 | 23 | 5 | 3 |
| Age, years, mean (s.d.) | 32.9 (13.3) | 32.4 (13.0) | 29.8 (10.7) | 26.2 (8.2) |
| Age range, years | 11 to 77 | 9 to 67 | 15 to 73 | 13 to 58 |
| Younger than 18 years, *n* | 174 | 46 | 6 | 26 |
| Women, *n* (%) | 1,045 (63.7) | 770 (57.5) | 117 (57.6) | 148 (47.7) |
| Education, years, mean (s.d.) | 12.0 (3.7) | 13.6 (3.6) | 13.2 (3.0) | 12.1 (2.9) |
| Mean framewise displacement, mm, median (IQR) | 0.093 (0.066 to 0.131) | 0.100 (0.072 to 0.138) | 0.122 (0.088 to 0.169) | 0.128 (0.094 to 0.177) |
| Retained data, min, median | 7.5 | 7.5 | 7.5 | 7.6 |
| HAMD-17 total from item scores, mean (s.d.), *n* | 20.0 (6.8), 942 |  |  |  |
| First episode / recurrent, *n* | 1,022 / 456 |  | 0 / 58 | 203 / 107 |
| Drug-naive / medicated, *n* | 359 / 726 |  | 0 / 165 | 28 / 228 |

Patients with MDD and controls form the sample of the primary analysis. Comparisons between these two groups: age, Welch’s *t* test, *P* = 0.35. Sex, χ<sup>2</sup> test with continuity correction, *P* = 6.8 × 10<sup>−4</sup>. Education, Welch’s *t* test, *P* = 5.7 × 10<sup>−32</sup>. Mean framewise displacement, Mann–Whitney *U* test, *P* = 2.5 × 10<sup>−5</sup>. Episode and medication history were not recorded for all patients, so these rows do not sum to the group size. In patients with bipolar disorder, episode status was recorded at two of the five sites. These variables were not analyzed in patients with bipolar disorder or schizophrenia. HAMD-17, 17-item Hamilton Depression Rating Scale. IQR, interquartile range.

Patients had higher scores than controls at 22 of the 23 sites, with a pooled difference of Hedges’ *g* = 0.281 (heterogeneity *I*^2^ = 18%; Fig. 2d). The difference remained significant in leave-one-site-out analyses, in each sex, after exclusion of participants with outlying connectivity or with high head motion, in patients on and off medication at the time of scanning, and with education as a covariate. Coefficients ranged from 0.229 to 0.308 across all 34 analyses (Fig. 3a and Supplementary Table 2). It also held across six alternative preprocessing pipelines, and in each the score exceeded its shuffled versions (Fig. 3b). Weights derived from DIRECT also distinguished patients from controls at held-out sites, with an incremental *R*^2^ of 2.62% (permutation *P* = 0.002; Fig. 3c).

**Fig. 3.**
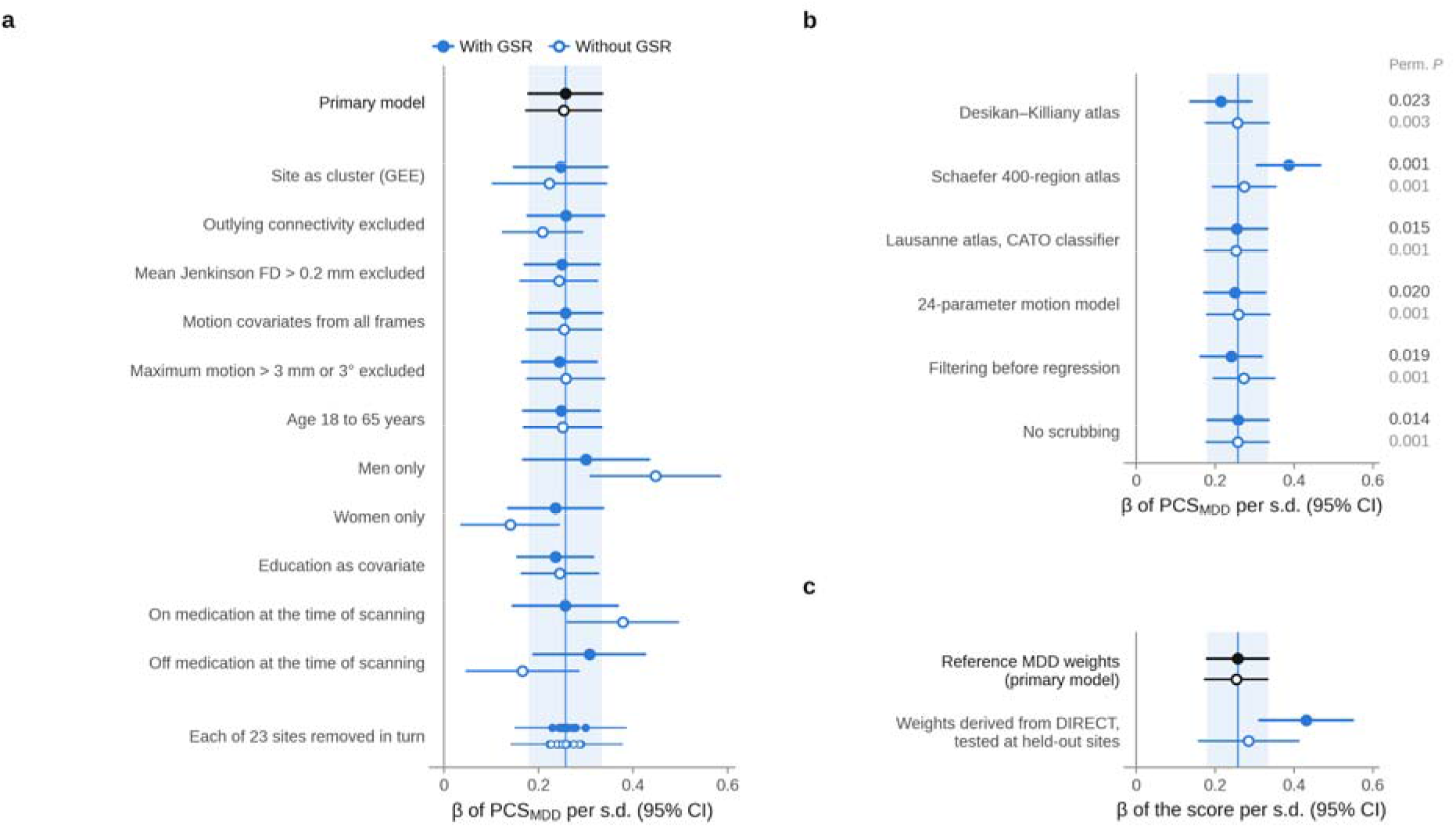
Sensitivity of the association to sample, processing and weights. Points are coefficients of the standardized score from logistic regression of diagnosis with age, sex, mean framewise displacement, mean DVARS and site as covariates, unless an analysis changed them (Methods), with 95% confidence intervals. Filled circles are analyses with global signal regression (GSR), and open circles are analyses without it. The vertical line and the shaded band mark the coefficient and the 95% confidence interval of the primary model. **a**, The primary model, 11 variations of the sample or the model, and the removal of each of the 23 sites in turn. The 23 site-removal estimates are shown as one row of points, and the line spans the lowest lower to the highest upper 95% confidence limit of these analyses (individual estimates in Supplementary Table 2). **b**, Six alternative preprocessing pipelines. Numbers give the one-sided permutation *P* of the weight-permutation test with GSR (upper) and without GSR (lower). **c**, Reference weights and weights derived from DIRECT and tested at held-out sites. The interval of the held-out estimate uses the standard error scaled by the permutation of diagnostic labels within sites (β = 0.431, 95% confidence interval (0.312, 0.550), two-sided permutation *P* = 0.002, incremental *R*^2^ = 2.62%). Sample sizes of panels **a** and **b** are given in Supplementary Table 2, and panel **c** pools the held-out scores of all 1,641 patients and 1,339 controls.

The signal was not confined to a few connections. When PCS_MDD_ was recomputed from only the connections with the largest absolute weights, the incremental *R*^2^ rose from 1.05% to 1.45% with the top 5% of connections and fell to 0.38% with the top 0.1% (6 connections; Extended Data Fig. 3). PCS_MDD_ explained more variance than 99.84% of single connections, despite their in-sample advantage, and it remained significant when mean within-network and mean between-network connectivity (seven canonical networks) were added to the model (*z* = 5.59, *P* < 0.001).

### The difference is present in first-episode drug-naive patients

Episode and medication history identified 325 first-episode drug-naive, 312 first-episode medicated and 332 recurrent medicated patients. First-episode drug-naive patients had higher PCS_MDD_ than controls (standardized difference = 0.29; Fig. 4a), as did first-episode medicated (0.26) and recurrent medicated patients (0.28; all *P*_FDR_ < 0.001), and the patient groups did not differ significantly from one another (all *P*_FDR_ ≥ 0.907; Supplementary Table 3). Without GSR, however, first-episode drug-naive patients did not differ significantly from controls (0.13, *P*_FDR_ = 0.111) and had lower scores than first-episode medicated patients (*P*_FDR_ = 0.034).

**Fig. 4.**
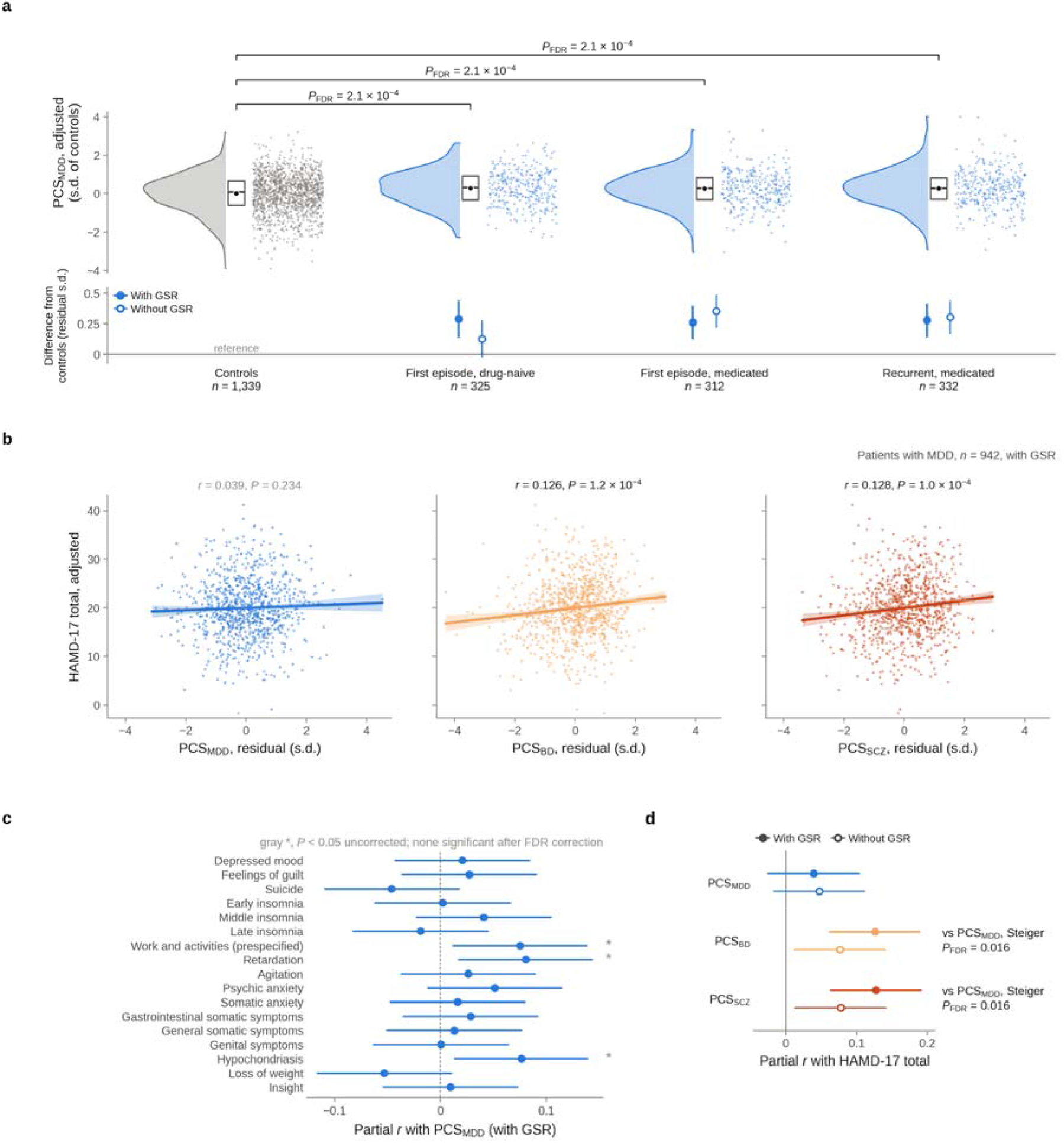
PCS_MDD_ and clinical variables. **a**, Covariate-adjusted PCS_MDD_ with GSR in controls (*n* = 1,339) and in three patient groups defined by episode and medication (first-episode drug-naive, *n* = 325; first-episode medicated, *n* = 312; recurrent medicated, *n* = 332), in units of the standard deviation of controls (elements as in Fig. 2a). Brackets give *P*_FDR_ of the differences from controls. Points below are these differences with 95% confidence intervals, estimated as two-sided contrasts of one linear model with group, age, sex, mean framewise displacement, mean DVARS and site, and expressed in units of its residual standard deviation, with GSR (filled circles) and without GSR (open circles). First-episode drug-naive patients had higher PCS_MDD_ than controls with GSR (standardized difference = 0.29, 95% confidence interval (0.14, 0.43), *t*(2,278) = 3.88, *P*_FDR_ = 2.1 × 10^−4^) and not without GSR (0.13, 95% confidence interval (−0.02, 0.27), *P*_FDR_ = 0.111). Comparisons were two-sided with Benjamini–Hochberg FDR correction. **b**, Covariate-adjusted HAMD-17 total against the residual PCS_MDD_, PCS_BD_ and PCS_SCZ_ in 942 patients with MDD, with GSR. Lines show the partial regression slope with its 95% confidence band. Partial Pearson correlations were *r* = 0.039 for PCS_MDD_ (95% confidence interval (−0.025, 0.104), *P* = 0.234), *r* = 0.126 for PCS_BD_ (*P* = 1.2 × 10^−4^) and *r* = 0.128 for PCS_SCZ_ (*P* = 1.0 × 10^−4^), all two-sided. **c**, Partial Pearson correlations of the 17 HAMD-17 items with PCS_MDD_ in 979 patients with item scores (17 sites), adjusted as in **b**, with GSR and 95% confidence intervals. Gray asterisks mark *P* < 0.05 uncorrected. No item was significant after FDR correction across the 17 items (Supplementary Table 4). **d**, Partial correlations of the HAMD-17 total with the scores for MDD, bipolar disorder and schizophrenia in patients with MDD, with 95% confidence intervals from the Fisher transformation (filled circles, with GSR; open circles, without GSR). With GSR, the correlations with PCS_BD_ and PCS_SCZ_ exceeded that with PCS_MDD_ (Steiger’s test, *z* = −2.40 and −2.41, both *P*_FDR_ = 0.016).

### PCS_MDD_ is not linked to severity and not specific to depression

Within patients, PCS_MDD_ was not significantly associated with symptom severity on the 17-item Hamilton Depression Rating Scale, with or without GSR (HAMD-17 total; partial Pearson correlation with GSR, *r* = 0.039, *P* = 0.234; Fig. 4b and Supplementary Table 4). We therefore found no support for an association with severity, although the test had only 57% power to detect the correlation reported for this scale (*r* = 0.07)^8^. Item 7 (work and activities) was nominally associated with PCS_MDD_ (*r* = 0.075, *P* = 0.020), as were two other items, but none of the 17 items survived correction (all *P*_FDR_ ≥ 0.11; Fig. 4c). With GSR, PCS_MDD_ did not differ between severity categories and was not associated with anxiety severity, age at onset or number of episodes (all *P* > 0.05; Supplementary Tables 3 and 4). The HAMD-17 total correlated more strongly with the scores for bipolar disorder (PCS_BD_; *r* = 0.126) and schizophrenia (PCS_SCZ_; *r* = 0.128) than with PCS_MDD_ (Steiger’s test, both *P*_FDR_ = 0.016; Fig. 4d).

PCS_SCZ_ was higher in patients with schizophrenia than in controls (*z* = 5.83, *P*_FDR_ < 0.001, permutation *P* = 0.002), whereas PCS_BD_ did not reach significance in patients with bipolar disorder (*z* = 1.93, *P*_FDR_ = 0.060; Fig. 5a). However, the scores were not confined to their own diagnoses. Patients with MDD had higher PCS_BD_ (*z* = 6.55) and PCS_SCZ_ (*z* = 5.38; both *P*_FDR_ < 0.001) than controls, although the MDD map correlated with these two maps across connections at *r* = 0.22 and 0.28 (Extended Data Fig. 4). Conversely, PCS_MDD_ distinguished patients with schizophrenia (*z* = 4.07, *P*_FDR_ < 0.001) and bipolar disorder (*z* = 2.53, *P*_FDR_ = 0.014) from controls and did not differ significantly between patients with MDD and patients with bipolar disorder or schizophrenia at shared sites (both *P*_FDR_ ≥ 0.163; Extended Data Table 1). The three neurodegenerative scores, included as negative controls, were also higher in patients with MDD (*z* = 5.90 to 8.35, all *P* < 0.001; Fig. 5b).

**Fig. 5.**
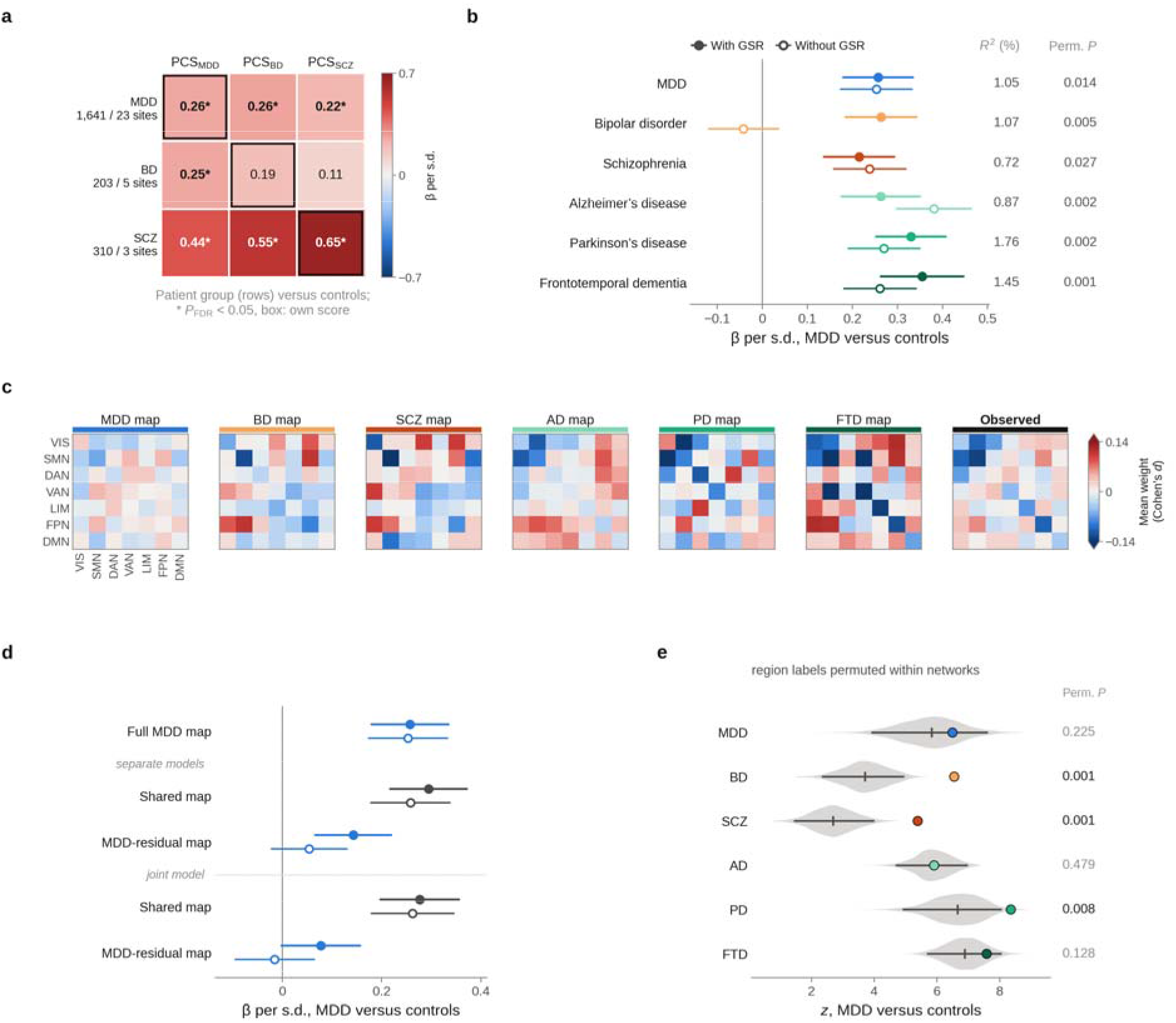
Overlap between the MDD map and maps of other disorders. **a**, Coefficients of PCS_MDD_, PCS_BD_ and PCS_SCZ_ for each patient group compared with controls from the same sites (MDD, 1,641 patients and 1,339 controls at 23 sites; bipolar disorder, 203 and 287 at 5 sites; schizophrenia, 310 and 167 at 3 sites), from logistic regression with age, sex, mean framewise displacement, mean DVARS and site as covariates, with GSR (Extended Data Table 1). Asterisks mark two-sided *P*_FDR_ < 0.05, and boxes mark each group’s own score. **b**, Coefficient of each score for distinguishing the 1,641 patients with MDD from the 1,339 controls (model as in **a**), with 95% confidence intervals, the incremental McFadden *R*^2^ and the one-sided permutation *P* of the weight-permutation test (both with GSR). **c**, Mean weight within (diagonal) and between the seven canonical networks for the six reference maps and for the patient–control difference map observed in DIRECT (Supplementary Methods), with GSR, on one color scale clipped at the 98th percentile of absolute values (arrows). **d**, Coefficients of the scores from the full MDD map, the shared map and the MDD-residual map, tested separately and jointly in the model of **b**. Gray marks the shared map. In the joint model, the coefficient of the MDD-residual score was 0.078 (95% confidence interval (−0.001, 0.157), *P* = 0.054). **e**, Observed *z* of each score (dots) against 1,000 permutations of region labels within canonical networks (gray densities). Lines span the 2.5th to 97.5th percentiles, ticks mark the medians, and numbers give the one-sided permutation *P* (Extended Data Table 3). In **b**, **d** and **e**, blue marks the MDD map, orange the other psychiatric maps and green the neurodegenerative maps, and filled circles are analyses with GSR and open circles analyses without it. AD, Alzheimer’s disease; BD, bipolar disorder; FTD, frontotemporal dementia; PD, Parkinson’s disease; SCZ, schizophrenia.

### Most of the signal of the MDD map is shared with other maps

Exploratory analyses examined why maps of distinct disorders (Fig. 5c) distinguished the same groups. Each of the other five scores also exceeded its shuffled versions (permutation *P* ≤ 0.027; Fig. 5b), as did those from four of the five further maps in the toolbox, all except that for obsessive–compulsive disorder (Supplementary Table 5).

Together, the other five maps explained 12.3% of the variance of the MDD map across connections (Extended Data Table 2). We therefore divided the MDD map into the part predicted by the other maps (the shared map) and the remainder (the MDD-residual map). Scores from both parts distinguished patients from controls (both *P* < 0.001). The score from the shared map had *z* = 7.47 (*R*^2^ = 1.40%) and that from the MDD-residual map *z* = 3.66 (*R*^2^ = 0.33%; permutation *P* = 0.032). With both scores in one model, the residual score had *z* = 1.93 (*P* = 0.054; Fig. 5d), and *z* = 2.03 (*P* = 0.042) with mean connectivity also in the model (Extended Data Table 2).

Shuffling keeps the mean weight of a map and thus its link to mean connectivity, which was lower in patients (β = −0.233; Extended Data Table 2). Shuffled scores had a mean *z* of 2.29, and 59.2% were significant. When region labels were permuted instead, so that each region kept its profile of weights, PCS_MDD_ exceeded scores from maps permuted across all regions (permutation *P* = 0.012) but not those from maps permuted within canonical networks (permutation *P* = 0.225; Fig. 5e and Extended Data Table 3). In the same within-network test, the bipolar disorder, schizophrenia and Parkinson’s disease scores exceeded their permuted versions (permutation *P* ≤ 0.008), and the Alzheimer’s disease and frontotemporal dementia scores did not. Finally, PCS_MDD_ was not associated with head motion (all *P* ≥ 0.291), whereas the bipolar disorder, Alzheimer’s disease and frontotemporal dementia scores correlated with it (Extended Data Fig. 5).

### Without global signal regression, PCS_MDD_ mostly reflects mean connectivity

Without GSR, PCS_MDD_ again distinguished the groups and exceeded its shuffled versions (permutation *P* = 0.001), but it correlated with mean connectivity at *r* = −0.98 (with GSR, *r* = −0.21), and with mean connectivity as a covariate its incremental *R*^2^ fell to 0.08% (with GSR, 0.72%; Extended Data Fig. 2 and Extended Data Table 2), and the MDD-residual score no longer distinguished the groups.

## Discussion

In an independent multisite Chinese sample, PCS_MDD_ distinguished patients from controls and, with GSR, did so in first-episode drug-naive patients. However, the score was not significantly associated with symptom severity, and it was not specific to depression, because it was also elevated in patients with schizophrenia and bipolar disorder and the scores for these and for three neurodegenerative disorders distinguished patients with MDD from controls.

The MDD score generalizes beyond the cohorts in which it was developed. It distinguished patients from controls in a sample that had not contributed to the map, across sites and variations of sample and processing, and its coefficient was close to that of the original test cohort^8^. With GSR, the difference was also present in first-episode drug-naive patients, unlike the reduced default mode connectivity that the earlier consortium analysis linked to medication^3^.

By contrast, PCS_MDD_ was not significantly associated with symptom severity, anxiety or course of illness. Gruber et al. found that the score correlated with self-reported severity and differed by remission status, whereas its association with the clinician-rated HAMD did not reach significance^8^. The DIRECT release has no self-report scale, and for the HAMD our confidence interval includes their correlation (Fig. 4b), so the two studies agree on the clinician-rated scale, although our limited power cannot exclude a small association. The HAMD was nevertheless related to connectivity in these patients, because the bipolar disorder and schizophrenia scores correlated with it (Fig. 4d), so a restricted range of severity is an unlikely explanation. With GSR, its elevation was similar in first-episode drug-naive and recurrent medicated patients and across severity categories. We therefore suggest that the score marks the presence of the illness rather than its current severity and is in this sense more trait-like than state-like, although the difference by remission status in the original study^8^ indicates a state-dependent part that cross-sectional data cannot resolve.

What PCS_MDD_ measures appears to be common to several disorders. A connectivity classifier of MDD likewise generalized to schizophrenia^19^. The scores for five other disorders distinguished the same patients from controls, and the part of the MDD map that those maps share did so at least as well as the full map. The part that they do not share, in turn, retained a weaker signal, of borderline significance once the shared part was in the model. In addition, the MDD map did not significantly outperform versions of itself with regions rearranged within canonical networks, which suggests that its information lies at the level of networks. Alterations at this level can be shared across diagnoses, as connectivity within the frontoparietal network was reduced across psychotic and affective illness^20^. Common genetic risk is likewise shared across psychiatric disorders^21^, as are functional and structural alterations^12,13^, and we therefore suggest that the score may index an alteration of network architecture that these disorders have in common. The same may hold for the three neurodegenerative maps, which were intended as negative controls, because depressive symptoms are common in Alzheimer’s and Parkinson’s disease^22,23^ and neurodegenerative syndromes target large-scale networks, including the default mode and salience networks^24^, that are also altered in depression^2^.

The effect is small. PCS_MDD_ explained about 1% of the variance in diagnosis beyond covariates, and the scores of patients and controls overlapped by 91%, a value within the 87–95% reported for single imaging measures in MDD^5^. The score therefore cannot serve as a diagnostic marker for individual patients and supports inference at the group level only. By comparison, weights derived from DIRECT explained more than twice as much variance at held-out sites (Fig. 3c), which may reflect signal that does not transfer across populations and pipelines or their larger training sample.

Several limitations should be considered. First, this study is not a direct replication, because the reference map is a meta-analysis that includes the original test cohort and our processing differed in four respects (Methods). Second, DIRECT is a single additional sample, ages ranged from 9 to 77 years, repetition times differed between sites, and the bipolar disorder and schizophrenia groups came from five and three sites. Third, clinical data were incomplete, in that HAMD versions differed across sites, item scores were available at 17 of the 23 sites, episode and medication history were recorded for only some patients (Table 1), and remission status was not available. Fourth, the analyses of the shared signal were exploratory and uncorrected for multiple testing, and the reference maps share part of their control samples^7^, which can make them correlate. Fifth, a residual of noisy maps retains shared signal, so the MDD-residual score cannot establish specificity. The bipolar disorder, Alzheimer’s disease and frontotemporal dementia scores also correlated with head motion, so residual motion, arousal and site effects in the data sets underlying the maps may contribute to the shared component to an unknown extent. Sixth, the cross-sectional design cannot show within-person change with illness or treatment. Seventh, a weighted average of connections also carries the mean level of connectivity, which was lower in patients. With GSR, the primary result remained when mean connectivity was in the model, but without GSR the score was almost collinear with it, so the results without GSR cannot show a disorder-related pattern.

In conclusion, the connectome-wide difference in depression captured by PCS_MDD_ generalizes to an independent population, and its signal appears to lie at the level of canonical networks and to be shared with other psychiatric and neurodegenerative maps. PCS_MDD_ may therefore index a dysconnectivity pattern shared across several brain disorders more than a signature of depression. Polyconnectomic scores currently support group-level research, and claims of disorder specificity require tests against other disorders’ maps and mean connectivity, with and without GSR.

## Methods

### Preregistration

The study was preregistered on the Open Science Framework on 14 November 2026, before the imaging data were opened and the clinical data were received (https://osf.io/e29ud). The registration fixed the primary model, the two parts of the primary test, the covariates and the exclusion thresholds. The other planned analyses were detailed in an analysis plan of the same day, which was not deposited with the registration (Supplementary Data 1). Analyses defined after the results were known are reported as exploratory. Six deviations are listed in Extended Data Table 4. The main ones are that the planned quality-control exclusion could not be applied, because no list was provided, and that two planned tests were replaced after they proved to underestimate the standard error.

### Study sample

The Phase II release of DIRECT^25,17^, with its extension to bipolar disorder and schizophrenia^18^, contains imaging data for 3,525 participants from 23 sites in China and phenotypic data for 3,519 of them. We obtained it under a data use agreement with the consortium (approval number U0212). Local ethics committees approved the research protocols, and written informed consent was obtained from all participants^26,27^. Patients with MDD were diagnosed according to ICD-10 or DSM-IV criteria^17^. Sex was taken from the phenotypic data, and no information on ethnicity was available. Symptom severity was rated with the 17-item Hamilton Depression Rating Scale (HAMD-17)^28^. Because the consortium total summed 24 items at sites that used the 24-item version, we recomputed the total from the first 17 item scores. Patients were classified as drug-naive if they had never received medication and as medicated if past or current use was recorded, and first-episode status was taken from the phenotypic data.

Participants were excluded if age, sex, site or diagnosis was missing, if less than 4 min of data remained after scrubbing or if fewer than 50% of the vertices of any atlas region carried valid signal (Extended Data Fig. 1). At one site, the repetition time was taken as 4.4 s from the acquisition parameters listed in the release^17^, and 8 participants whose files recorded 6.6 s were excluded (Supplementary Methods). A first analysis excluded this site because its repetition time could not be confirmed (Extended Data Table 2). A site entered a patient–control comparison if it contributed at least 10 participants to each group, and a subgroup was analyzed if it contained at least 50 participants. The recurrent drug-naive group (*n* = 34) was therefore not analyzed.

### MRI acquisition and processing

Imaging was performed at 3 T at 22 sites and at 1.5 T at one^17^. The repetition time was 2.0 s at 20 sites, 2.5 s at two^17,26^ and 4.4 s at one^17^, the echo time 25 to 40 ms and the flip angle 90°, and 150 to 250 volumes were acquired (site-level parameters in the consortium report^17^). Preprocessing was harmonized across sites. After a joint training course, every site applied the same DPABISurf protocol^29^, which calls fMRIPrep 20.2.1^30^ and FreeSurfer^31^. The protocol discards the first 10 volumes and projects the functional data to the fsaverage5 surface.

From these surface time series, we reimplemented the processing steps of the Connectivity Analysis TOolbox (CATO 3.2.2)^32^, the pipeline that produced the reference weights. We regressed the six head-motion parameters, their first derivatives, the white-matter and cerebrospinal fluid signals and, in the primary analysis, the global signal, and applied a band-pass filter (0.01–0.1 Hz). A frame and the one before it were removed if framewise displacement^33^ exceeded 0.25 mm and DVARS (the root mean square of the frame-to-frame signal change) exceeded the third quartile plus 1.5 times the interquartile range of that participant, the CATO defaults. Mean framewise displacement and mean DVARS were included as participant-level covariates. Time series were averaged within the 114 cortical regions of the Lausanne parcellation^34^ distributed with CATO, and functional connectivity was the Pearson correlation between each pair of regions, without Fisher transformation (6,441 connections). Our processing differed from that of the original study in four respects. The input was in fsaverage5 surface space instead of individual anatomical space, one white-matter and one cerebrospinal fluid regressor replaced the eight tissue regressors of the CATO default, DVARS was computed from cortical vertices in percent units, and participants with less than 4 min of retained data were excluded (Supplementary Methods).

### Polyconnectomic scores

A polyconnectomic score is the mean, over connections, of a participant’s connectivity multiplied by the published case–control effect size (Cohen’s *d*) of that connection^7^. We took the effect-size maps (the reference maps) from the PCS toolbox of Libedinsky et al. (https://github.com/dutchconnectomelab/pcs-toolbox, commit 3320c70b159b114b4f54e2722602a3aa176cb760) in the version derived with GSR. The MDD map is a random-effects meta-analysis of four data sets (884 patients and 1,605 controls)^7^. One of them is the test cohort of the original study, and none includes DIRECT. From the same toolbox, we used the maps for bipolar disorder, schizophrenia, Alzheimer’s disease, Parkinson’s disease and frontotemporal dementia. Its maps for five further disorders were used in exploratory analyses (Supplementary Methods). The data sets behind each map are listed in Supplementary Table 6. Each score was standardized within the sample of the model in which it was used, so that coefficients refer to one standard deviation.

### Statistical analysis

Tests were two-sided at α = 0.05, except for the one-sided permutation tests. Unless stated otherwise, age, sex, site and head motion (mean framewise displacement and mean DVARS) were covariates. *P* values were corrected for the false discovery rate (FDR) with the Benjamini–Hochberg procedure^35^ within each family of tests (Supplementary Methods), and negative-control tests were not corrected. *P* values below 0.001 are reported as *P* < 0.001 in the text and are uncorrected unless marked *P*_FDR_. Analyses were run in Python 3.9.18 with NumPy 1.26.4^36^, SciPy 1.13.1^37^, statsmodels 0.14.4^38^, scikit-learn 1.5.2 and NiBabel 5.3.2, and figures were drawn with Matplotlib 3.9.4. A large language model (Claude, Anthropic) was used to assist with writing the analysis code and with drafting and editing the text. The authors reviewed the code, the output and the text and take responsibility for the content.

### Primary analysis

The primary model was a logistic regression of diagnosis (MDD or healthy control) on PCS_MDD_ with age, sex, mean framewise displacement, mean DVARS and site (fixed effect) as covariates. We report the coefficient with its Wald 95% confidence interval, the incremental McFadden *R*^2^ relative to the covariate model and the area under the receiver operating characteristic curve of both models. The primary test had two parts. The coefficient of PCS_MDD_ had to be positive with two-sided *P* < 0.05, and the score had to exceed shuffled versions of itself in a permutation test of the weights (the weight-permutation test, one-sided permutation *P* < 0.05). In this test, the weights were shuffled across connections 1,000 times, the score and the primary model were recomputed each time, and the permutation *P* was (1 + the number of shuffled *z* values at or above the observed *z*)/1,001. Shuffling preserves the distribution and the mean of the weights and removes their spatial arrangement, so the second part tests the arrangement. It was one-sided because we expected higher scores in patients.

We also estimated Hedges’ *g*^39^ for the covariate-adjusted score at each site and pooled the site estimates in a random-effects meta-analysis^40^, and we compared the coefficient with the original estimate^8^ using a *z* test, with the original standard error derived from its 95% confidence interval. Three analyses were adapted from the original study. The score was recomputed from the top 100%, 50%, 20%, 10%, 5%, 1% and 0.1% of connections ranked by absolute weight, because the weight files do not contain the *P* values used for thresholding there. Mean within-network and mean between-network connectivity (seven canonical networks^41^) were added to the model as covariates. The primary model was fitted to each single connection, and the incremental *R*^2^ of PCS_MDD_ was ranked within that distribution.

### Secondary analyses

To test whether the difference is present in first-episode drug-naive patients, we modeled the score as a function of group (controls and the patient groups defined by episode and medication) and the covariates of the primary model. First-episode drug-naive patients were compared with controls as a contrast of this model, in units of the residual standard deviation, and the other pairs of groups were also compared. Welch’s *t* tests on covariate-adjusted scores, as preregistered, are given in Supplementary Table 3 (Extended Data Table 4).

To test the association with symptom severity, we computed the partial Pearson correlation between PCS_MDD_ and the HAMD-17 total in patients, adjusted for the covariates of the primary model. The power of this test was computed for the correlation reported in the original study. We also examined item 7 (work and activities), all 17 items, the Hamilton Anxiety Rating Scale total, four severity categories (HAMD-17 ≤ 7, 8–16, 17–23 and ≥ 24) and two clinical variables (age at onset and number of episodes, partial Spearman correlation).

To test weights derived from DIRECT, each site was held out in turn. At each remaining site, Cohen’s *d* between patients and controls was computed for every connection after regression of age, sex, mean framewise displacement and mean DVARS, and the site values were pooled in a random-effects meta-analysis. The score of the held-out site was computed with these weights, and the scores of all held-out sites entered the primary model. Because the score of each site depends on the labels of the other sites, the model-based standard error is too small. We therefore permuted diagnostic labels within sites 500 times and repeated the whole procedure each time. We report the two-sided permutation *P* (at least 0.002 with 500 permutations) and a confidence interval in which the standard error is multiplied by the standard deviation of the permuted *z* values.

To test the scores for bipolar disorder and schizophrenia in patients with those diagnoses and to assess specificity, PCS_MDD_, PCS_BD_ and PCS_SCZ_ were each compared between patients with MDD, bipolar disorder and schizophrenia and controls from the same sites (nine tests). The weight-permutation test was applied to each disorder’s own score. PCS_MDD_ was also compared directly between patient groups at shared sites, and in patients with MDD the correlations of PCS_BD_ and PCS_SCZ_ with the HAMD-17 total were compared with that of PCS_MDD_ using Steiger’s test^42^. The scores for the three neurodegenerative disorders, the only neurological disorders in the toolbox, were tested between patients with MDD and controls as negative controls.

### Sensitivity analyses

The primary model was repeated with 11 variations of the sample or the model (Supplementary Table 2). These were site as a cluster in generalized estimating equations with an exchangeable correlation structure^43^, exclusion of participants with outlying connectivity as defined in the original study, exclusion of participants with mean Jenkinson framewise displacement above 0.2 mm^44,45^, exclusion of participants listed in the release as exceeding 3 mm or 3° of maximum head motion, motion covariates computed over all frames, restriction to ages 18 to 65 years, each sex, patients on and off medication at the time of scanning, and years of education as an additional covariate. The model was also refitted after removal of each site in turn (leave-one-site-out analyses). Six alternative preprocessing pipelines were run in full. These were the Desikan–Killiany atlas^46^ and the Schaefer 400-region atlas^47^, each with the toolbox map for the same atlas, the Lausanne atlas mapped with the CATO classifier, a 24-parameter motion model^48^, band-pass filtering of the data and the regressors before regression, and no scrubbing. All analyses above were repeated without GSR, with the toolbox weights derived without GSR.

### Exploratory analyses

The following analyses were not preregistered and were defined after the results above were known. They used the sample, covariates and model of the primary analysis and were not corrected for multiple testing. When each was defined and how its result was to be read are given in the Supplementary Methods.

Because the scores for the other disorders also distinguished patients with MDD from controls, we examined the overlap between maps. We computed the Pearson correlations among the six maps across connections and among the six scores and mean connectivity (the mean of the 6,441 connections) across participants, and we added mean connectivity to the primary model as a covariate. To separate the part of the MDD map that the other maps share from the part they do not, we regressed the MDD map on the other five maps and an intercept across connections by ordinary least squares. We refer to the fitted vector as the shared map and to the residual vector as the MDD-residual map. A score was computed from each, both were tested in the primary model separately and jointly, and the weight-permutation test was applied to the MDD-residual score.

We also applied the weight-permutation test to each of the other maps and counted how many of the 1,000 scores from shuffled MDD weights reached two-sided parametric significance. To test whether the arrangement of the MDD map carries information beyond the weight profiles of its regions, we permuted the labels of the 114 regions, so that each region kept its profile of weights while its position changed, either across all regions or within each of the seven canonical networks (1,000 permutations each). To examine whether head motion contributes to the scores, we computed partial correlations between each score and the two motion measures within patients and within controls, adjusted for age, sex and site, and refitted the primary model without the motion covariates. Further checks are described in the Supplementary Methods and reported in Extended Data Table 2.

## Supporting information

Supplementary Data 1 (analysis plan)

## Data availability

The DIRECT Phase II data are available from the DIRECT Consortium to researchers who sign its data use agreement (https://rfmri.org/DIRECTPhase2). The agreement does not permit redistribution of the data. The release, including the bipolar disorder and schizophrenia subsets, is also listed in the Psychological Science Data Bank (https://doi.org/10.57760/sciencedb.psych.00689)^18^. The effect-size maps are available in the PCS toolbox repository (https://github.com/dutchconnectomelab/pcs-toolbox). The preregistration is available at https://osf.io/e29ud. The registration is embargoed and will be made public on publication.

## Code availability

Polyconnectomic weights were taken from the PCS toolbox (https://github.com/dutchconnectomelab/pcs-toolbox, commit 3320c70b). The Python code used for preprocessing and analysis, with its tests, is available from the corresponding author on request and will be deposited in a public repository with a DOI on publication.

## Acknowledgements

We thank the DIRECT Consortium and the participating sites for sharing the Phase II data. The numerical calculations reported in this paper were fully performed at TUBITAK ULAKBIM, High Performance and Grid Computing Center (TRUBA resources).

## Author contributions

M.A.Ş.: conceptualization, methodology, software, formal analysis, investigation, visualization, writing – original draft. Y.Ç.: conceptualization, methodology, software, formal analysis, investigation, visualization, validation, writing – original draft, writing – review and editing. M.C.Ç.: investigation, validation, writing – review and editing. A.T.A.: investigation, validation, writing – review and editing. D.A.: investigation, writing – review and editing. DIRECT Consortium: data curation (collection and preprocessing of the Phase II data). H.A.V.: conceptualization, supervision, project administration, writing – review and editing. All authors approved the final manuscript.

## Ethics

Described in the Methods (approval by the local ethics committees of the participating sites, written informed consent, data use agreement approval number U0212).

## Extended Data

**Extended Data Fig. 1.**
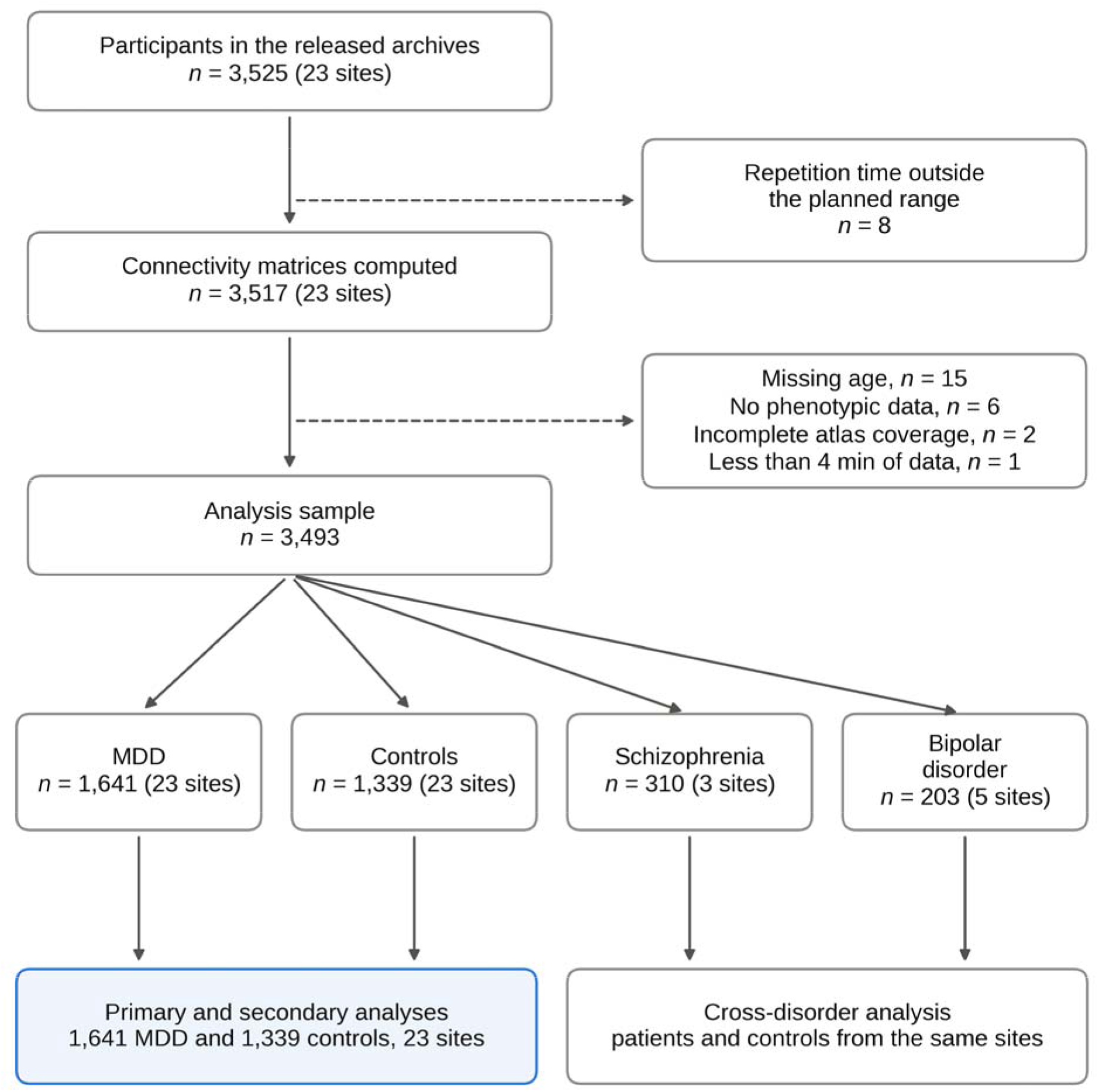
Flow of participants. Dashed arrows indicate exclusions, and each participant is counted once. Exclusion criteria are given in the Methods. Results without the site recorded at 4.4 s are given in Extended Data Table 2.

**Extended Data Fig. 2.**
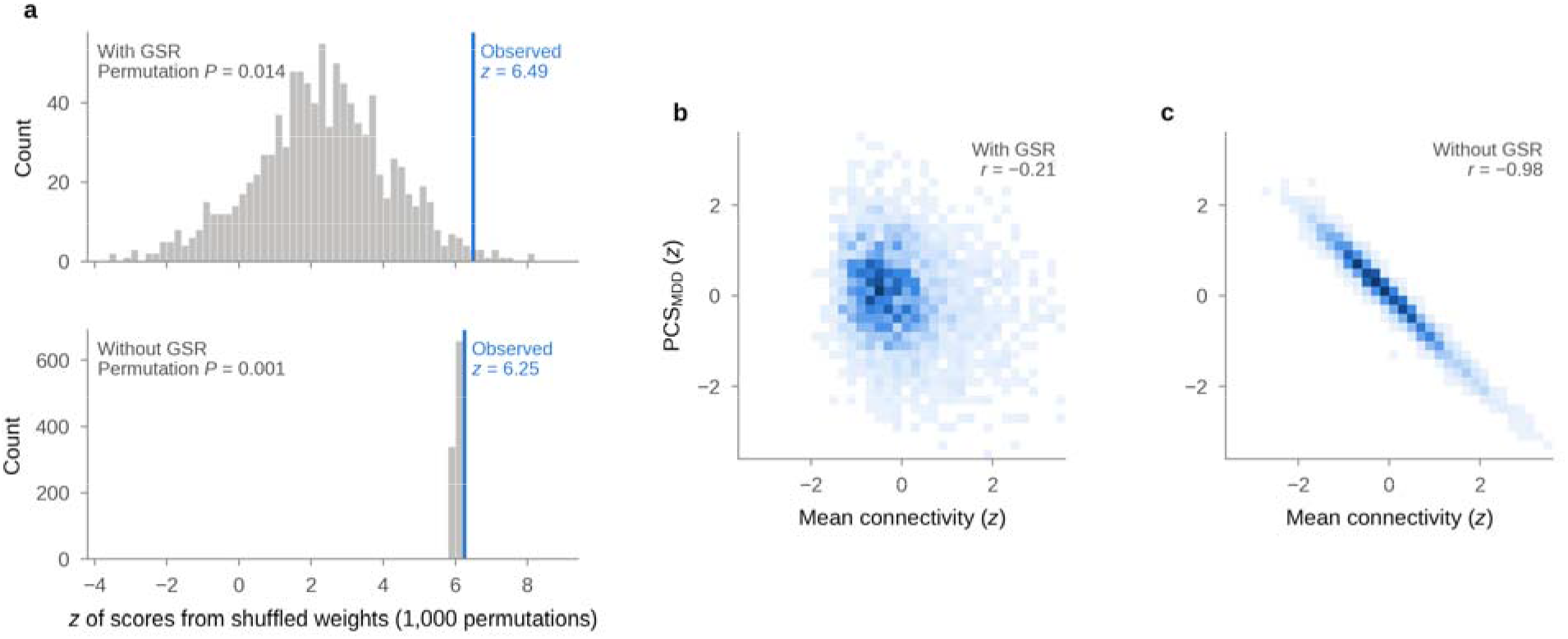
The score without global signal regression. **a**, The *z* values of 1,000 scores computed with shuffled weights (gray bars) and the observed *z* (blue line), with GSR (top) and without GSR (bottom). **b**,**c**, PCS_MDD_ against mean connectivity across the 6,441 connections in 2,980 participants, with GSR (**b**) and without GSR (**c**). In **a**, the vertical axes differ in scale. In **b** and **c**, darker cells contain more participants.

**Extended Data Fig. 3.**
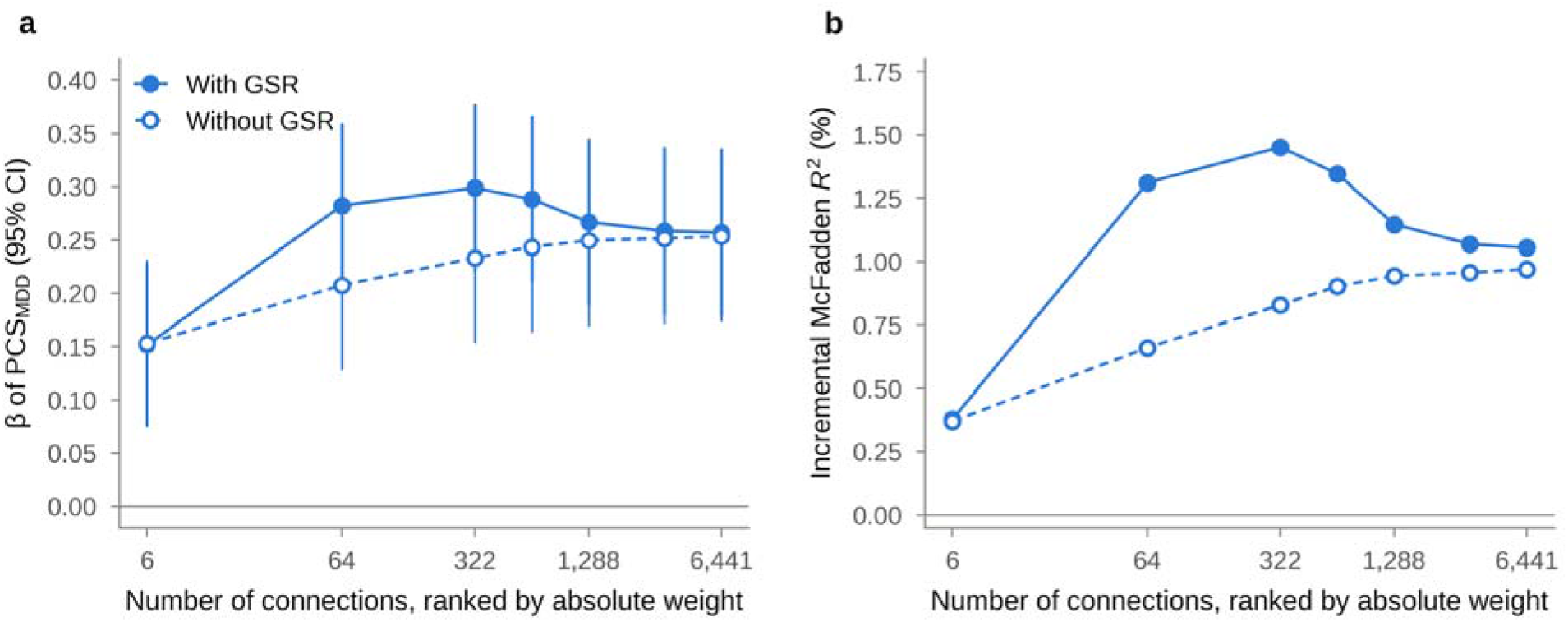
Scores from the connections with the largest weights. Coefficient of PCS_MDD_ with 95% confidence intervals (**a**) and incremental McFadden *R*^2^ (**b**), when the score was computed from the top 0.1%, 1%, 5%, 10%, 20%, 50% and 100% of connections ranked by absolute weight (6 to 6,441 connections, logarithmic axis). Filled circles are analyses with GSR, and open circles are analyses without it.

**Extended Data Fig. 4.**
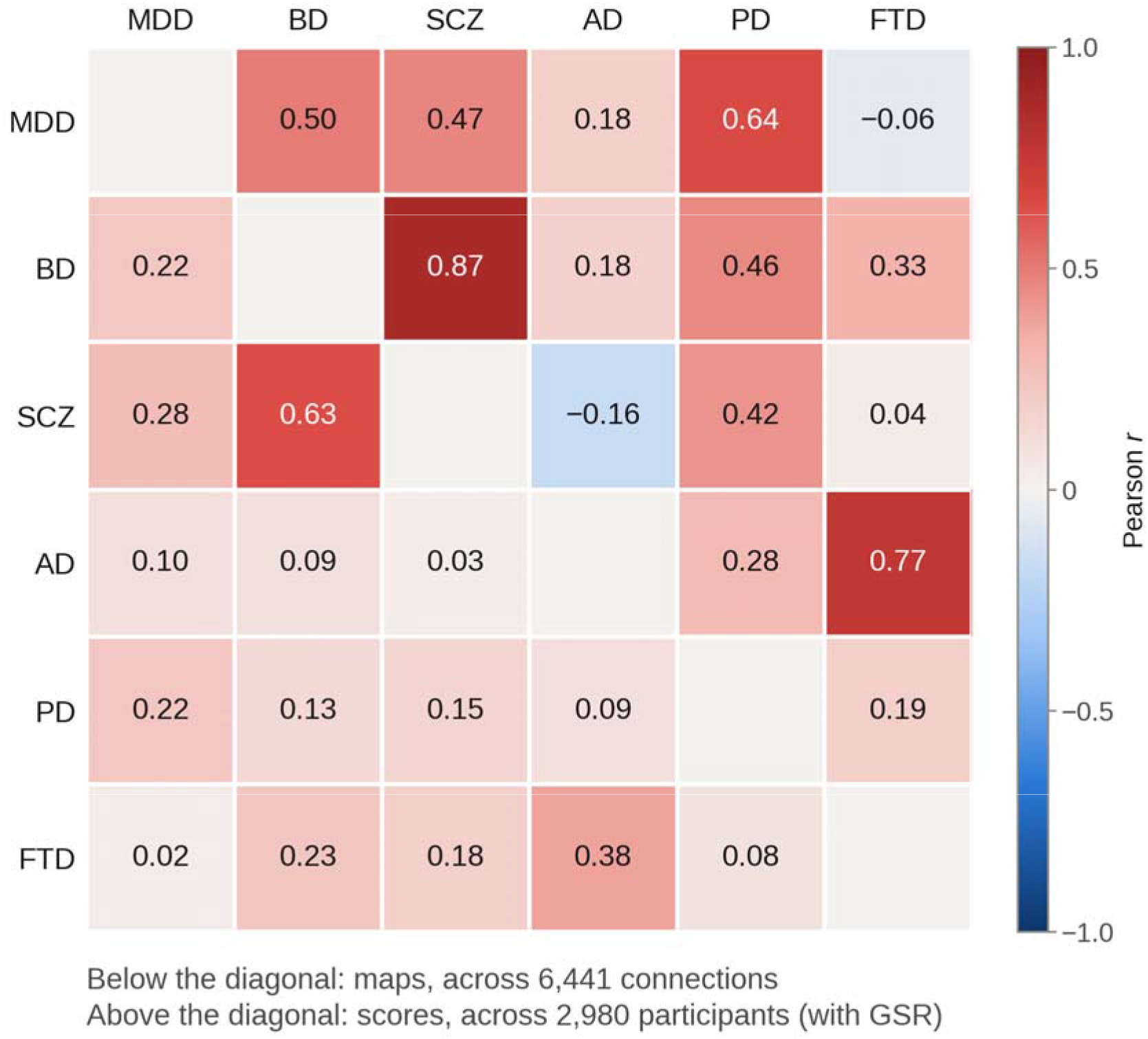
Similarity of the reference maps. Pearson correlations among the six reference maps across 6,441 connections (below the diagonal) and among the six scores across 2,980 participants (above the diagonal), with GSR.

**Extended Data Fig. 5.**
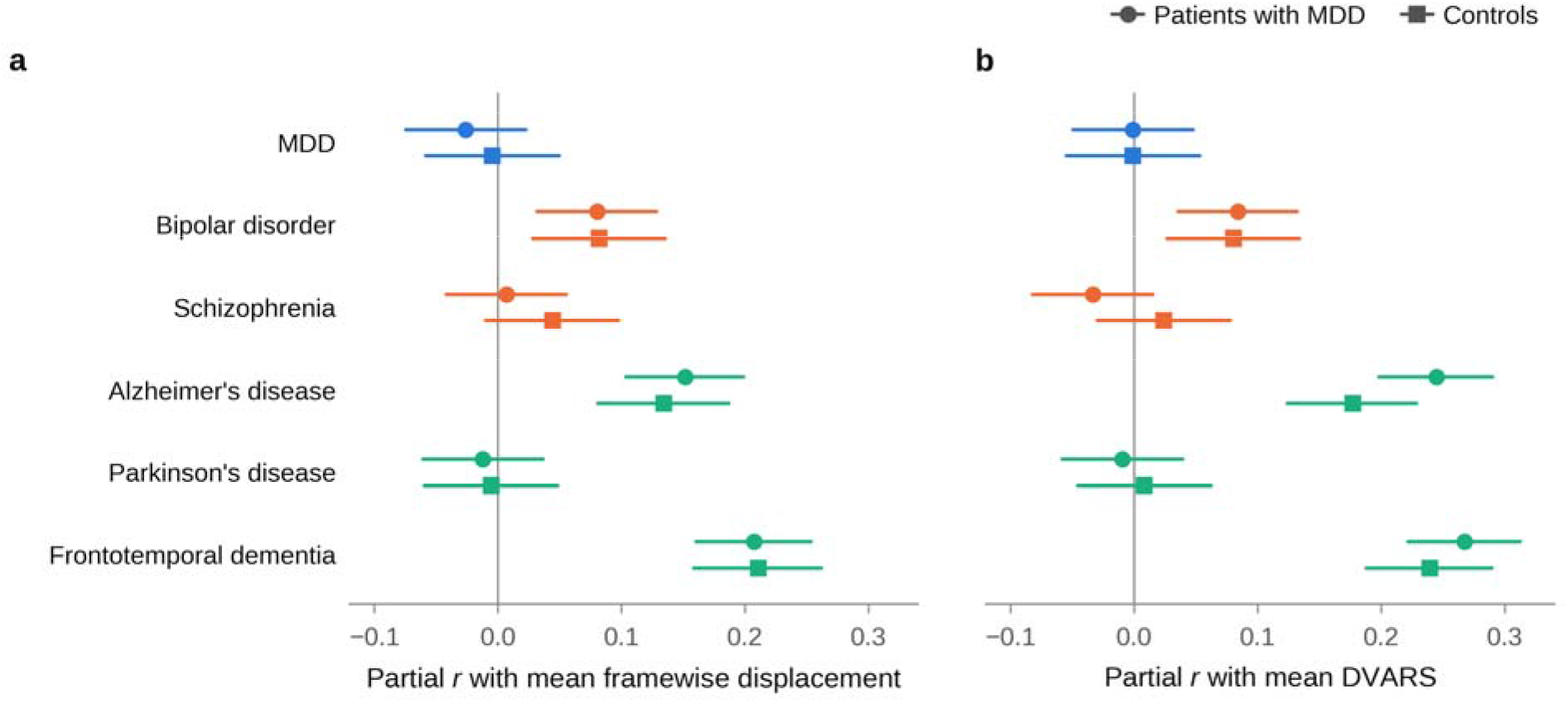
Scores and head motion. Partial correlations, with 95% confidence intervals, between each score and mean framewise displacement (**a**) and mean DVARS (**b**) in patients with MDD (circles, *n* = 1,641) and in controls (squares, *n* = 1,339), adjusted for age, sex and site, in the analysis with GSR. Colors as in Fig. 5.

**Extended Data Table 1.** Each score compared between each patient group and controls from the same sites.

| **Patient group** | **Score** | **Patients / controls** | **Sites** | **β (95% CI), with GSR** | ***P*<sub>FDR</sub>** | **Permutation *P*** | **β (95% CI), without GSR** | ***P*<sub>FDR</sub>** | **Permutation *P*** |
|---|---|---|---|---|---|---|---|---|---|
| MDD | PCS<sub>MDD</sub> | 1,641 / 1,339 | 23 | 0.257 (0.179 to 0.335) | 3.8 × 10<sup>−10</sup> | 0.014 | 0.253 (0.174 to 0.333) | 3.7 × 10<sup>−9</sup> | 0.001 |
| MDD | PCS<sub>BD</sub> | 1,641 / 1,339 | 23 | 0.263 (0.184 to 0.342) | 3.8 × 10<sup>−10</sup> |  | −0.042 (−0.120 to 0.036) | 0.375 |  |
| MDD | PCS<sub>SCZ</sub> | 1,641 / 1,339 | 23 | 0.215 (0.137 to 0.293) | 1.6 × 10<sup>−7</sup> |  | 0.238 (0.158 to 0.319) | 2.8 × 10<sup>−8</sup> |  |
| Bipolar disorder | PCS<sub>MDD</sub> | 203 / 287 | 5 | 0.253 (0.057 to 0.449) | 0.014 |  | 0.187 (−0.012 to 0.386) | 0.101 |  |
| Bipolar disorder | PCS<sub>BD</sub> | 203 / 287 | 5 | 0.188 (−0.003 to 0.379) | 0.060 | 0.192 | −0.179 (−0.370 to 0.013) | 0.101 | 0.665 |
| Bipolar disorder | PCS<sub>SCZ</sub> | 203 / 287 | 5 | 0.110 (−0.077 to 0.298) | 0.250 |  | 0.075 (−0.121 to 0.270) | 0.467 |  |
| Schizophrenia | PCS<sub>MDD</sub> | 310 / 167 | 3 | 0.436 (0.226 to 0.646) | 7.2 × 10<sup>−5</sup> |  | 0.421 (0.217 to 0.625) | 1.6 × 10<sup>−4</sup> |  |
| Schizophrenia | PCS<sub>BD</sub> | 310 / 167 | 3 | 0.548 (0.335 to 0.760) | 8.2 × 10<sup>−7</sup> |  | −0.077 (−0.284 to 0.130) | 0.467 |  |
| Schizophrenia | PCS<sub>SCZ</sub> | 310 / 167 | 3 | 0.647 (0.429 to 0.864) | 1.6 × 10<sup>−8</sup> | 0.002 | 0.409 (0.202 to 0.616) | 2.5 × 10<sup>−4</sup> | 0.122 |
| MDD versus bipolar disorder | PCS<sub>MDD</sub> | 345 / 203 | 5 | 0.171 (−0.021 to 0.364) | 0.163 |  | 0.138 (−0.066 to 0.343) | 0.368 |  |
| MDD versus schizophrenia | PCS<sub>MDD</sub> | 133 / 310 | 3 | 0.088 (−0.131 to 0.307) | 0.431 |  | 0.010 (−0.217 to 0.236) | 0.934 |  |

Logistic regression of diagnosis on the standardized score with age, sex, mean framewise displacement, mean DVARS and site as covariates. *P* values are two-sided and corrected across the nine tests with the Benjamini–Hochberg procedure. The last two rows compare PCS<sub>MDD</sub> directly between patients with MDD and patients with bipolar disorder or schizophrenia at shared sites (the patient column gives patients with MDD / other patients, and positive coefficients indicate higher scores in patients with MDD), corrected across the two comparisons. The one-sided permutation *P* from 1,000 weight permutations was computed for each score in its own patient group and for PCS<sub>MDD</sub> in MDD. GSR, global signal regression.

**Extended Data Table 2.** Exploratory analyses with and without global signal regression.

| **Analysis** | **With GSR** | **Without GSR** |
|---|---|---|
| **Overlap between maps** |  |  |
| Variance of the MDD map explained by the other five maps | 12.3% | 20.6% |
| PCS<sub>MDD</sub> with mean connectivity as covariate, β (95% CI) | 0.219 (0.139 to 0.299) | 0.378 (−0.038 to 0.793) |
| PCS<sub>MDD</sub> with mean connectivity as covariate, incremental *R*<sup>2</sup>, % | 0.72 | 0.08 |
| Correlation of PCS<sub>MDD</sub> with mean connectivity across participants, *r* | −0.21 | −0.98 |
| PCS<sub>MDD</sub> with the three neurodegenerative scores as covariates, β (95% CI) (Supplementary Methods) | 0.171 (0.057 to 0.286) | 0.167 (−0.260 to 0.594) |
| Score from the shared map, β (95% CI) | 0.295 (0.217 to 0.372) | 0.258 (0.178 to 0.338) |
| Score from the MDD-residual map, β (95% CI) | 0.143 (0.066 to 0.220) | 0.054 (−0.022 to 0.130) |
| Score from the MDD-residual map, permutation *P* | 0.032 | 0.270 |
| Joint model, shared map, β (95% CI) | 0.277 (0.197 to 0.356) | 0.263 (0.180 to 0.346) |
| Joint model, MDD-residual map, β (95% CI) | 0.078 (−0.001 to 0.157) | −0.015 (−0.095 to 0.064) |
| **Other maps** |  |  |
| Score from the bipolar disorder map, MDD versus controls, β (95% CI), permutation *P* | 0.263 (0.184 to 0.342), 0.005 | −0.042 (−0.120 to 0.036), 0.001 |
| Score from the schizophrenia map, MDD versus controls, β (95% CI), permutation *P* | 0.215 (0.137 to 0.293), 0.027 | 0.238 (0.158 to 0.319), 0.975 |
| Score from the Alzheimer’s disease map, MDD versus controls, β (95% CI), permutation *P* | 0.263 (0.176 to 0.351), 0.002 | 0.381 (0.298 to 0.464), 0.001 |
| Score from the Parkinson’s disease map, MDD versus controls, β (95% CI), permutation *P* | 0.330 (0.252 to 0.407), 0.002 | 0.270 (0.191 to 0.350), 0.001 |
| Score from the frontotemporal dementia map, MDD versus controls, β (95% CI), permutation *P* | 0.355 (0.263 to 0.447), 0.001 | 0.261 (0.181 to 0.342), 0.001 |
| **Comparison with the map observed in DIRECT** |  |  |
| Correlation of the map observed in DIRECT with the MDD map, *r* (range across site removals) (Supplementary Methods) | 0.237 (0.220 to 0.250) | 0.117 (0.099 to 0.131) |
| Correlation with the bipolar disorder map, *r* (range) (Supplementary Methods) | 0.311 (0.287 to 0.330) | 0.055 (0.016 to 0.085) |
| Correlation with the schizophrenia map, *r* (range) (Supplementary Methods) | 0.264 (0.237 to 0.291) | 0.074 (0.043 to 0.114) |
| Correlation with the Alzheimer’s disease map, *r* (range) (Supplementary Methods) | 0.299 (0.273 to 0.312) | 0.309 (0.290 to 0.322) |
| Correlation with the Parkinson’s disease map, *r* (range) (Supplementary Methods) | 0.244 (0.231 to 0.253) | 0.262 (0.240 to 0.277) |
| Correlation with the frontotemporal dementia map, *r* (range) (Supplementary Methods) | 0.371 (0.339 to 0.399) | 0.207 (0.181 to 0.243) |
| **Head motion** |  |  |
| PCS<sub>MDD</sub> without motion covariates, β (95% CI) | 0.257 (0.179 to 0.335) | 0.255 (0.176 to 0.335) |
| **Further checks** |  |  |
| Scores from the 1,000 shuffled maps of the primary test with two-sided parametric *P* < 0.05, % | 59.2 | 100.0 |
| *z* of the 1,000 shuffled scores of the primary test, mean (range) | 2.29 (−3.54 to 8.16) | 6.03 (5.81 to 6.24) |
| Primary permutation test with 10,000 permutations, permutation *P* (Monte Carlo 95% interval) (Supplementary Methods) | 0.0065 (0.0049 to 0.0081) | 0.0001 (0.0000 to 0.0003) |
| Scores from 10,000 shuffled maps with two-sided parametric *P* < 0.05, % (Supplementary Methods) | 56.6 | 100.0 |
| Mean connectivity alone, β (95% CI) (Supplementary Methods) | −0.233 (−0.315 to −0.151) | −0.245 (−0.324 to −0.165) |
| Score from the mean-centered shared map, β (95% CI) (Supplementary Methods) | 0.286 (0.209 to 0.364) | 0.272 (0.192 to 0.352) |
| Score from the mean-centered shared map, adjusted for mean connectivity, β (95% CI) (Supplementary Methods) | 0.242 (0.162 to 0.323) | 0.226 (0.080 to 0.373) |
| Score from the MDD-residual map, adjusted for mean connectivity, β (95% CI) (Supplementary Methods) | 0.132 (0.054 to 0.209) | −0.004 (−0.083 to 0.075) |
| Joint model with mean connectivity: mean-centered shared score, β (95% CI) (Supplementary Methods) | 0.223 (0.140 to 0.306) | 0.246 (0.094 to 0.398) |
| Joint model with mean connectivity: MDD-residual score, β (95% CI) (Supplementary Methods) | 0.083 (0.003 to 0.162) | −0.040 (−0.122 to 0.042) |
| PCS<sub>MDD</sub> with the square of age as covariate, β (95% CI) (Supplementary Methods) | 0.257 (0.179 to 0.334) | 0.256 (0.177 to 0.336) |
| Weights averaging the reference and DIRECT-derived maps, tested at held-out sites, β (95% CI), incremental *R*<sup>2</sup>, % (Supplementary Methods) | 0.410 (0.319 to 0.501), 2.56 | 0.276 (0.172 to 0.380), 1.07 |
| **Site with a repetition time of 4.4 s** |  |  |
| Site excluded (22 sites, 1,603 patients and 1,289 controls), β (95% CI), permutation *P* | 0.261 (0.182 to 0.340), 0.012 | 0.249 (0.169 to 0.329), 0.001 |
| Site processed with a repetition time of 2.2 s (23 sites, 1,645 patients and 1,339 controls), β (95% CI), permutation *P* | 0.257 (0.180 to 0.335), 0.014 | 0.254 (0.175 to 0.334), 0.001 |

All analyses used the sample (1,641 patients with MDD and 1,339 controls, except for the last two rows), covariates and model of the primary analysis and were not corrected for multiple testing. Permutation *P* values are one-sided and based on 1,000 weight permutations unless 10,000 are stated. With 1,000 permutations the smallest possible permutation *P* is 0.001. Analyses marked Supplementary Methods are described there, and the others in the Methods. The analysis without the site recorded at 4.4 s was the first analysis, run before this repetition time was established (Methods). GSR, global signal regression.

**Extended Data Table 3.** Permutation of region labels.

| **Map** | **Processing** | **Observed *z*** | **Null *z*, all regions, mean (s.d.)** | **Permutation *P*** | **Null *z*, within networks, mean (s.d.)** | **Permutation *P*** |
|---|---|---|---|---|---|---|
| MDD | With GSR | 6.49 | 2.12 (1.92) | 0.012 | 5.79 (0.94) | 0.225 |
| MDD-residual | With GSR | 3.66 | 0.07 (2.10) | 0.048 | 3.45 (1.11) | 0.434 |
| Bipolar disorder | With GSR | 6.55 | 1.86 (2.02) | 0.005 | 3.71 (0.69) | 0.001 |
| Schizophrenia | With GSR | 5.38 | 2.00 (1.98) | 0.047 | 2.71 (0.65) | 0.001 |
| Alzheimer’s disease | With GSR | 5.90 | −0.52 (2.26) | 0.002 | 5.87 (0.57) | 0.479 |
| Parkinson’s disease | With GSR | 8.35 | 3.03 (1.73) | 0.003 | 6.62 (0.80) | 0.008 |
| Frontotemporal dementia | With GSR | 7.58 | 1.21 (2.14) | 0.001 | 6.89 (0.60) | 0.128 |
| MDD | Without GSR | 6.25 | 6.01 (0.17) | 0.074 | 6.17 (0.12) | 0.235 |

The labels of the 114 regions were permuted 1,000 times, across all regions or within each of seven canonical networks, and the score and the primary model were recomputed. Each region keeps its profile of weights and changes its position. All scores were tested between patients with MDD and controls. Without GSR, the test was run for the MDD map only. Permutation *P* values are one-sided. GSR, global signal regression.

**Extended Data Table 4.** Deviations from the preregistration and the analysis plan.

| **Planned** | **Performed** | **Reason** |
|---|---|---|
| Repetition times outside 0.3–6 s stop the pipeline | 8 participants at one site whose files recorded 6.618 s were excluded | 89 participants at the site had 4.409 s, the value in the table of the data release |
| Participants who fail the consortium’s quality control are excluded | The exclusion was not applied. A sensitivity analysis excluding participants listed in the release as exceeding 3 mm or 3° of maximum head motion was added before the primary analysis was run | No quality-control list was provided with the release |
| Symptom severity is tested with the HAMD-17 total | The total was recomputed from the first 17 item scores. A second definition added the consortium total for patients without item scores | The consortium total equaled the sum of 24 items at sites that administered the 24-item version. The choice was made from the structure of the phenotypic data, before any analysis of the score |
| Analyses of sample-size dependence and of transfer to a second data set | Not run | These analyses require processing of a second data set, which was not undertaken |
| Pairwise group comparisons (episode and medication groups, severity categories) by Welch’s *t* test on covariate-adjusted scores | Reported as contrasts of the model that contains group, covariates and site. The planned test is given in Supplementary Table 3 | After the analyses had been completed, we found that the planned test underestimates the standard error when groups are unevenly distributed across sites |
| Weights derived from DIRECT tested with the standard error of the primary model | Reported with a two-sided permutation *P* from 500 within-site permutations of diagnostic labels and a confidence interval rescaled by the standard deviation of the permuted *z* values | The score of each held-out site depends on the labels of the other sites, which makes the model-based standard error too small. This was also found after the analyses had been completed |

The preregistration (https://osf.io/e29ud) specifies the hypotheses, the primary test and the classes of other analyses. Their details are given in the analysis plan of 14 November 2026, the day of preregistration, which was not deposited with the registration (Supplementary Data 1). The table of the data release is ref. 17, as cited in the Methods.

