## Supplementary Information for "Connectome-wide dysconnectivity signature generalizes across populations but is not specific to major depressive disorder"

### **Contents**

Supplementary Methods

Supplementary Tables 1–8

Supplementary References

Members of the DIRECT Consortium

Supplementary Data 1: analysis plan

### **Supplementary Methods**

#### ***Repetition time of one site***

At the site recorded at 4.4 s, the files gave a repetition time of 4.409 s for 89 participants and 6.618 s for 8. The primary analysis was also repeated in an exploratory analysis with the site processed at the 2.2 s given in another published table (main text ref. 26).

#### ***Additional exploratory checks***

Each exploratory analysis and the way its result would be read were defined before it was run, except for the count of significant shuffled scores, the 10,000-permutation run and the reading of cases in which the map observed in DIRECT resembled another map more than the MDD map, which were added after a first result had been seen. The count of significant shuffled scores and the permutation of region labels were added after the manuscript had been drafted. For the MDD-residual score, a positive coefficient together with a permutation *P* < 0.05 in the weight-permutation test was to be read as showing that the unshared part of the map also distinguishes the groups, and any other result as attributing the group difference to the shared part.

These checks used the sample, covariates and model of the primary analysis and were not corrected for multiple testing. Their results are reported in Extended Data Table 2.

To test whether PCS_MDD_ distinguishes the groups beyond the neurodegenerative scores, these three scores were added to the primary model as covariates.

To compare the reference maps with the pattern observed in DIRECT, the patient–control difference map, derived as in the held-out-site analysis from all sites, was correlated with each of the six reference maps, and this was repeated after removal of each site in turn. A difference between the correlation with the MDD map and the correlation with another map was taken to distinguish the two maps only if it kept its sign across all site removals.

To estimate the permutation *P* of the primary analysis more precisely, the weight-permutation test was repeated with 10,000 permutations and a different seed.

To separate the contribution of mean connectivity within the shared map, the shared map was divided into its constant term, whose score is proportional to mean connectivity, and the mean-centered remainder, and both were tested alone and in a joint model with the MDD-residual score.

To test for a nonlinear effect of age, the primary model was refitted with the square of age as an additional covariate.

The last three checks were added after the manuscript had been drafted.

#### ***Additional exploratory analyses***

These analyses used the sample of the primary analysis, with and without GSR, and were not corrected for multiple testing across analyses. These analyses were added after the manuscript had been drafted, and how each result would be read was written down before it was run. Their complete group-level outputs are available from the corresponding author on request.

All maps of the toolbox. All eleven maps of the toolbox for the Lausanne atlas, including those for attention-deficit/hyperactivity disorder, anxiety-related disorders, autism spectrum disorder, obsessive–compulsive disorder and schizoaffective disorder, were tested between patients with MDD and controls with the primary model and the weight-permutation test (1,000 permutations; Supplementary Table 5).

Overlap of the score distributions. PCS_MDD_ was adjusted for the covariates and site of the primary model and standardized to the controls. We computed Hedges’ *g*, Glass’s Δ, the overlapping coefficient from kernel density estimates and from two normal distributions with equal variance, the proportions of patients above the 95th and 97.5th percentiles of the controls, and the probability that a randomly chosen patient scores higher than a randomly chosen control. Confidence intervals are percentile intervals from 2,000 bootstrap resamples within site and group, with adjustment and standardization repeated in each resample (Supplementary Table 1).

Symptom dimensions. In patients with MDD who had HAMD-17 item scores, PCS_MDD_, the scores from the shared and MDD-residual maps, PCS_BD_ and PCS_SCZ_ were correlated with the HAMD-17 total and five subscales: the Bech six-item core subscale (ref. S1; items 1, 2, 7, 8, 10 and 13) and four factors restricted to the 17 items, namely anxiety–somatization (items 10, 11, 12, 13, 15 and 17), retardation (items 1, 7, 8 and 14), cognitive disturbance (items 2, 3 and 9) and sleep disturbance (items 4, 5 and 6). Partial Pearson correlations were adjusted for the covariates and site of the primary model, with Benjamini–Hochberg correction within each score across the five subscales. The correlations of the scores from the shared and MDD-residual maps with the HAMD-17 total were compared with that of PCS_MDD_ by Steiger’s test (Supplementary Table 7).

Combined map. At each held-out site, the reference MDD map and the map derived from the other sites were averaged with weights proportional to their effective sample sizes, and the score was tested as in the held-out-site analysis, with the same label permutations (Extended Data Table 2).

Network-level decomposition. Each weight of the MDD map was replaced by the mean weight of its block, defined by the canonical networks of its two regions (7 within-network and 21 between-network blocks), and the remainder was the map minus these block means. The scores from the block-mean map and from the remainder were tested alone and in one model. The block-mean score was tested against 1,000 shuffles of the block means across blocks, and the remainder score against 1,000 shuffles of its weights within blocks (Supplementary Table 8).

#### ***Prespecified HAMD-17 item***

Item 7 (work and activities) was prespecified as the HAMD-17 item closest to the loss-of-pleasure item of the Beck Depression Inventory, the only item associated with the score after correction in the original study (main text ref. 8).

#### ***Families for multiple-testing correction***

The Benjamini–Hochberg procedure was applied within seven families: the six pairwise comparisons of episode and medication groups, the ten pairwise comparisons of severity categories and controls, the 17 HAMD-17 items, the two clinical variables (age at onset and number of episodes), the nine patient–control tests of three scores in three patient groups, the two direct comparisons between patient groups and the two Steiger tests. Item 7 was tested on its own, as specified in the analysis plan, and also appears among the 17 items.

#### ***Mean weight of a map and the weight-permutation test***

A score carries the mean level of connectivity whenever its weights have a nonzero mean (−0.007 for the MDD map with GSR and −0.040 without). Shuffling the weights across connections preserves this mean, so shuffled scores keep the link to mean connectivity. If the coefficient of PCS_MDD_ had not been positive with *P* < 0.05, an equivalence test would have been run with bounds of ±0.14 per standard deviation, half of the original estimate (Supplementary Data 1).

#### ***Verification of the processing pipeline***

For the Desikan–Killiany and Schaefer atlases, all 68 and 400 regions were matched by name to the toolbox maps for the same atlases. The band-pass filter was a zero-phase second-order Butterworth filter. Framewise displacement was the sum of the absolute frame-to-frame changes in the six motion parameters, with rotations converted to millimeters on a 50-mm sphere. DVARS was expressed as a percentage of the participant’s mean cortical signal, because the raw signal scale differs across scanners. Mean values were taken over the retained frames, excluding the first. The 114 regions are labeled lausanne120 in the weight files. As a check on the atlas mapping, we applied the classifier distributed with CATO to fsaverage5 and compared the labels at the vertex level (median Dice coefficient across regions 0.960).

The band-pass filter was tested against a line-by-line transcription of the CATO 3.2.2 source code, with agreement within 10^−10^ at three repetition times. Framewise displacement, DVARS, the scrubbing rule and the motion covariates were tested against values computed by hand from their CATO definitions. The pipeline was not compared with CATO end to end. Region names on fsaverage5 matched the column names of the weight files for all 114 regions.

### **Supplementary Tables**

**Supplementary Table 1 | Overlap of PCS_MDD_ between patients with MDD and controls**

| **Statistic** | **With GSR, estimate (95% CI)** | **Without GSR, estimate (95% CI)** |
| --- | --- | --- |
| Hedges’ *g* | 0.248 (0.175 to 0.325) | 0.238 (0.168 to 0.313) |
| Glass’s Δ | 0.238 (0.168 to 0.309) | 0.243 (0.173 to 0.318) |
| Overlapping coefficient, kernel density estimate, % | 91.3 (87.8 to 93.6) | 89.9 (86.6 to 92.0) |
| Overlapping coefficient, normal distributions with equal variance, % | 90.1 (87.1 to 93.0) | 90.5 (87.6 to 93.3) |
| Patients above the 95th percentile of controls, % | 7.4 (5.8 to 9.4) | 9.5 (7.7 to 13.0) |
| Patients above the 97.5th percentile of controls, % | 4.4 (2.8 to 6.4) | 6.3 (4.5 to 8.2) |
| Probability that a patient scores higher than a control | 0.563 (0.542 to 0.585) | 0.568 (0.548 to 0.590) |

Exploratory analysis in the sample of the primary analysis (1,641 patients with MDD and 1,339 controls, 23 sites). The score was adjusted for the covariates and site of the primary model and standardized to the controls. Confidence intervals are percentile intervals from 2,000 bootstrap resamples within site and group. By definition, 5% and 2.5% of controls lie above their 95th and 97.5th percentiles. GSR, global signal regression.

**Supplementary Table 2 | Sensitivity analyses of the primary model**

| **Analysis** | ***n*** | **Sites** | **β (95% CI), with GSR** | ***P*** | **β (95% CI), without GSR** | ***P*** |
| --- | --- | --- | --- | --- | --- | --- |
| Primary model | 2,980 | 23 | 0.257 (0.179 to 0.335) | 8.6 × 10^−11^ | 0.253 (0.174 to 0.333) | 4.1 × 10^−10^ |
| Site as cluster (generalized estimating equations) | 2,980 | 23 | 0.247 (0.148 to 0.346) | 9.7 × 10^−7^ | 0.223 (0.103 to 0.344) | 2.8 × 10^−4^ |
| Participants with outlying connectivity excluded | 2,750 / 2,566 | 23 | 0.258 (0.176 to 0.339) | 5.4 × 10^−10^ | 0.209 (0.125 to 0.292) | 1.1 × 10^−6^ |
| Mean Jenkinson framewise displacement > 0.2 mm excluded | 2,897 | 23 | 0.250 (0.171 to 0.329) | 5.6 × 10^−10^ | 0.243 (0.161 to 0.325) | 5.7 × 10^−9^ |
| Motion covariates computed over all frames | 2,980 | 23 | 0.257 (0.179 to 0.334) | 8.6 × 10^−11^ | 0.254 (0.175 to 0.334) | 3.5 × 10^−10^ |
| Maximum head motion > 3 mm or 3° excluded | 2,870 | 23 | 0.244 (0.165 to 0.323) | 1.4 × 10^−9^ | 0.258 (0.176 to 0.340) | 6.5 × 10^−10^ |
| Age 18 to 65 years | 2,750 | 22 | 0.248 (0.168 to 0.329) | 1.5 × 10^−9^ | 0.251 (0.168 to 0.334) | 2.8 × 10^−9^ |
| Men only | 1,018 | 15 | 0.301 (0.168 to 0.434) | 9.2 × 10^−6^ | 0.447 (0.309 to 0.585) | 2.0 × 10^−10^ |
| Women only | 1,815 | 23 | 0.236 (0.135 to 0.337) | 4.3 × 10^−6^ | 0.140 (0.036 to 0.244) | 0.008 |
| Years of education as covariate | 2,970 | 23 | 0.236 (0.156 to 0.315) | 7.2 × 10^−9^ | 0.245 (0.164 to 0.327) | 4.0 × 10^−9^ |
| Patients on medication at the time of scanning | 1,561 | 12 | 0.257 (0.146 to 0.368) | 5.7 × 10^−6^ | 0.379 (0.262 to 0.495) | 2.0 × 10^−10^ |
| Patients off medication at the time of scanning | 1,501 | 15 | 0.308 (0.190 to 0.426) | 3.1 × 10^−7^ | 0.166 (0.048 to 0.285) | 0.006 |
| One site removed (1 of 23, ordered by coefficient) | 2,447 | 22 | 0.299 (0.212 to 0.387) | 1.8 × 10^−11^ | 0.289 (0.200 to 0.378) | 1.8 × 10^−10^ |
| One site removed (2 of 23, ordered by coefficient) | 2,796 | 22 | 0.278 (0.198 to 0.359) | 1.2 × 10^−11^ | 0.254 (0.172 to 0.337) | 1.4 × 10^−9^ |
| One site removed (3 of 23, ordered by coefficient) | 2,694 | 22 | 0.272 (0.190 to 0.354) | 8.0 × 10^−11^ | 0.240 (0.157 to 0.323) | 1.6 × 10^−8^ |
| One site removed (4 of 23, ordered by coefficient) | 2,779 | 22 | 0.263 (0.182 to 0.343) | 1.4 × 10^−10^ | 0.287 (0.204 to 0.369) | 8.9 × 10^−12^ |
| One site removed (5 of 23, ordered by coefficient) | 2,892 | 22 | 0.261 (0.182 to 0.340) | 8.6 × 10^−11^ | 0.249 (0.169 to 0.329) | 9.6 × 10^−10^ |
| One site removed (6 of 23, ordered by coefficient) | 2,926 | 22 | 0.260 (0.181 to 0.338) | 8.1 × 10^−11^ | 0.251 (0.170 to 0.331) | 9.0 × 10^−10^ |
| One site removed (7 of 23, ordered by coefficient) | 2,910 | 22 | 0.259 (0.181 to 0.338) | 8.3 × 10^−11^ | 0.250 (0.170 to 0.331) | 1.0 × 10^−9^ |
| One site removed (8 of 23, ordered by coefficient) | 2,776 | 22 | 0.259 (0.179 to 0.339) | 2.5 × 10^−10^ | 0.259 (0.177 to 0.341) | 7.2 × 10^−10^ |
| One site removed (9 of 23, ordered by coefficient) | 2,918 | 22 | 0.259 (0.180 to 0.337) | 1.0 × 10^−10^ | 0.256 (0.176 to 0.336) | 4.4 × 10^−10^ |
| One site removed (10 of 23, ordered by coefficient) | 2,940 | 22 | 0.258 (0.180 to 0.337) | 9.2 × 10^−11^ | 0.255 (0.175 to 0.336) | 4.1 × 10^−10^ |
| One site removed (11 of 23, ordered by coefficient) | 2,916 | 22 | 0.258 (0.180 to 0.337) | 1.1 × 10^−10^ | 0.258 (0.178 to 0.338) | 2.6 × 10^−10^ |
| One site removed (12 of 23, ordered by coefficient) | 2,920 | 22 | 0.257 (0.178 to 0.335) | 1.5 × 10^−10^ | 0.250 (0.170 to 0.330) | 8.9 × 10^−10^ |
| One site removed (13 of 23, ordered by coefficient) | 2,916 | 22 | 0.257 (0.178 to 0.335) | 1.4 × 10^−10^ | 0.261 (0.181 to 0.341) | 1.9 × 10^−10^ |
| One site removed (14 of 23, ordered by coefficient) | 2,907 | 22 | 0.256 (0.178 to 0.335) | 1.7 × 10^−10^ | 0.240 (0.160 to 0.321) | 4.4 × 10^−9^ |
| One site removed (15 of 23, ordered by coefficient) | 2,885 | 22 | 0.253 (0.174 to 0.331) | 3.2 × 10^−10^ | 0.258 (0.177 to 0.339) | 3.7 × 10^−10^ |
| One site removed (16 of 23, ordered by coefficient) | 2,891 | 22 | 0.252 (0.173 to 0.330) | 3.6 × 10^−10^ | 0.274 (0.193 to 0.355) | 3.6 × 10^−11^ |
| One site removed (17 of 23, ordered by coefficient) | 2,825 | 22 | 0.252 (0.172 to 0.331) | 6.4 × 10^−10^ | 0.241 (0.159 to 0.323) | 7.6 × 10^−9^ |
| One site removed (18 of 23, ordered by coefficient) | 2,940 | 22 | 0.251 (0.173 to 0.329) | 2.8 × 10^−10^ | 0.259 (0.179 to 0.340) | 2.2 × 10^−10^ |
| One site removed (19 of 23, ordered by coefficient) | 2,816 | 22 | 0.250 (0.171 to 0.330) | 8.2 × 10^−10^ | 0.258 (0.176 to 0.340) | 6.7 × 10^−10^ |
| One site removed (20 of 23, ordered by coefficient) | 2,912 | 22 | 0.250 (0.171 to 0.328) | 4.6 × 10^−10^ | 0.239 (0.159 to 0.320) | 5.1 × 10^−9^ |
| One site removed (21 of 23, ordered by coefficient) | 2,885 | 22 | 0.248 (0.170 to 0.327) | 5.8 × 10^−10^ | 0.254 (0.173 to 0.334) | 7.2 × 10^−10^ |
| One site removed (22 of 23, ordered by coefficient) | 2,861 | 22 | 0.244 (0.165 to 0.323) | 1.6 × 10^−9^ | 0.227 (0.146 to 0.308) | 3.7 × 10^−8^ |
| One site removed (23 of 23, ordered by coefficient) | 2,808 | 22 | 0.229 (0.150 to 0.308) | 1.5 × 10^−8^ | 0.223 (0.141 to 0.305) | 8.8 × 10^−8^ |
| Desikan–Killiany atlas | 2,982 | 23 | 0.215 (0.137 to 0.292), 0.023 | 5.2 × 10^−8^ | 0.256 (0.177 to 0.336), 0.003 | 3.0 × 10^−10^ |
| Schaefer 400-region atlas | 2,978 | 23 | 0.386 (0.306 to 0.467), 0.001 | 6.2 × 10^−21^ | 0.274 (0.194 to 0.354), 0.001 | 2.0 × 10^−11^ |
| Lausanne atlas mapped with the CATO classifier | 2,980 | 23 | 0.254 (0.177 to 0.332), 0.015 | 1.3 × 10^−10^ | 0.253 (0.173 to 0.332), 0.001 | 4.7 × 10^−10^ |
| 24-parameter motion model | 2,980 | 23 | 0.250 (0.172 to 0.328), 0.020 | 2.8 × 10^−10^ | 0.259 (0.179 to 0.338), 0.001 | 1.6 × 10^−10^ |
| Band-pass filtering before regression | 2,980 | 23 | 0.241 (0.163 to 0.318), 0.019 | 1.5 × 10^−9^ | 0.273 (0.195 to 0.351), 0.001 | 5.5 × 10^−12^ |
| No scrubbing | 2,980 | 23 | 0.258 (0.180 to 0.336), 0.014 | 7.4 × 10^−11^ | 0.257 (0.178 to 0.336), 0.001 | 2.2 × 10^−10^ |

Where two sample sizes are given, the first is for the analysis with GSR and the second for the analysis without GSR. A site entered an analysis if it contributed at least 10 participants to each group, so the number of sites varies. In the Desikan–Killiany variant, two additional participants met the atlas coverage rule. For the six alternative preprocessing pipelines (last six rows), the value after the confidence interval is the one-sided permutation *P* from 1,000 weight permutations. Between-site heterogeneity of the site-level Hedges’ *g* in the primary sample was *I*^2^ = 18% with GSR and 62% without. GSR, global signal regression.

**Supplementary Table 3 | Pairwise comparisons of PCS_MDD_ between groups**

| **Comparison** | **Difference (95% CI), with GSR** | ***P*_FDR_** | **Planned test, Hedges’ *g*** | ***P*_FDR_** | **Difference (95% CI), without GSR** | ***P*_FDR_** | **Planned test, Hedges’ *g*** | ***P*_FDR_** |
| --- | --- | --- | --- | --- | --- | --- | --- | --- |
| First episode, medicated minus Controls | 0.26 (0.13 to 0.39) | 2.1 × 10^−4^ | 0.26 | 2.7 × 10^−5^ | 0.35 (0.22 to 0.48) | 7.1 × 10^−7^ | 0.36 | 1.6 × 10^−7^ |
| First episode, drug-naive minus Controls | 0.29 (0.14 to 0.43) | 2.1 × 10^−4^ | 0.29 | 8.1 × 10^−6^ | 0.13 (−0.02 to 0.27) | 0.111 | 0.13 | 0.058 |
| Recurrent, medicated minus Controls | 0.28 (0.15 to 0.41) | 2.1 × 10^−4^ | 0.27 | 2.0 × 10^−5^ | 0.30 (0.17 to 0.43) | 2.3 × 10^−5^ | 0.31 | 6.7 × 10^−6^ |
| First episode, medicated minus First episode, drug-naive | −0.03 (−0.22 to 0.16) | 0.907 | −0.03 | 0.880 | 0.23 (0.04 to 0.41) | 0.034 | 0.22 | 0.010 |
| First episode, medicated minus Recurrent, medicated | −0.02 (−0.18 to 0.14) | 0.907 | −0.02 | 0.880 | 0.05 (−0.11 to 0.21) | 0.538 | 0.05 | 0.531 |
| First episode, drug-naive minus Recurrent, medicated | 0.01 (−0.18 to 0.20) | 0.907 | 0.01 | 0.880 | −0.18 (−0.37 to 0.01) | 0.102 | −0.17 | 0.044 |
| HAMD-17 17–23 minus HAMD-17 8–16 | −0.02 (−0.20 to 0.17) | 0.864 | −0.02 | 0.839 | 0.00 (−0.18 to 0.18) | 0.976 | 0.00 | 0.977 |
| HAMD-17 17–23 minus HAMD-17 ≤ 7 | −0.05 (−0.35 to 0.25) | 0.864 | −0.06 | 0.839 | 0.31 (0.00 to 0.61) | 0.093 | 0.31 | 0.104 |
| HAMD-17 17–23 minus HAMD-17 ≥ 24 | −0.15 (−0.30 to 0.01) | 0.138 | −0.16 | 0.087 | −0.08 (−0.24 to 0.08) | 0.438 | −0.08 | 0.443 |
| HAMD-17 17–23 minus Controls | 0.23 (0.11 to 0.34) | 5.2 × 10^−4^ | 0.22 | 3.8 × 10^−5^ | 0.28 (0.17 to 0.40) | 6.0 × 10^−6^ | 0.29 | 5.5 × 10^−7^ |
| HAMD-17 8–16 minus HAMD-17 ≤ 7 | −0.04 (−0.36 to 0.29) | 0.864 | −0.04 | 0.839 | 0.31 (−0.02 to 0.63) | 0.103 | 0.28 | 0.130 |
| HAMD-17 8–16 minus HAMD-17 ≥ 24 | −0.13 (−0.33 to 0.07) | 0.344 | −0.15 | 0.235 | −0.09 (−0.29 to 0.12) | 0.512 | −0.08 | 0.542 |
| HAMD-17 8–16 minus Controls | 0.24 (0.07 to 0.41) | 0.015 | 0.24 | 0.003 | 0.28 (0.11 to 0.45) | 0.003 | 0.28 | 0.006 |
| HAMD-17 ≤ 7 minus HAMD-17 ≥ 24 | −0.10 (−0.41 to 0.22) | 0.794 | −0.10 | 0.728 | −0.39 (−0.71 to −0.07) | 0.040 | −0.37 | 0.049 |
| HAMD-17 ≤ 7 minus Controls | 0.28 (−0.02 to 0.57) | 0.138 | 0.26 | 0.087 | −0.02 (−0.32 to 0.27) | 0.969 | −0.02 | 0.971 |
| HAMD-17 ≥ 24 minus Controls | 0.37 (0.23 to 0.52) | 4.5 × 10^−6^ | 0.36 | 2.9 × 10^−7^ | 0.37 (0.22 to 0.51) | 6.0 × 10^−6^ | 0.37 | 3.8 × 10^−6^ |

Differences are contrasts of a linear model of the score on group, age, sex, mean framewise displacement, mean DVARS and site, in units of the residual standard deviation. The planned test is Welch’s *t* test on covariate-adjusted scores, which underestimates the standard error when groups are unevenly distributed across sites. *P* values are corrected with the Benjamini–Hochberg procedure within the six comparisons of episode and medication groups and within the ten comparisons of severity categories. GSR, global signal regression.

**Supplementary Table 4 | Partial correlations of PCS_MDD_ with clinical variables in patients with MDD**

| **Variable** | ***n*** | ***r* (95% CI), with GSR** | ***P*** | ***r* (95% CI), without GSR** | ***P*** |
| --- | --- | --- | --- | --- | --- |
| HAMD-17 total, recomputed from items | 942 | 0.039 (−0.025 to 0.104) | 0.234 | 0.047 (−0.017 to 0.111) | 0.152 |
| HAMD-17 total, second definition | 1,345 | 0.036 (−0.018 to 0.090) | 0.192 | 0.048 (−0.006 to 0.102) | 0.081 |
| Item 7, work and activities (prespecified) | 979 | 0.075 (0.012 to 0.138) | 0.020 | 0.056 (−0.007 to 0.119) | 0.081 |
| Hamilton Anxiety Rating Scale total | 839 | 0.036 (−0.033 to 0.104) | 0.306 | 0.050 (−0.018 to 0.118) | 0.152 |
| Age at onset (Spearman) | 1,251 | 0.015 (−0.041 to 0.070) | 0.610 (FDR 0.883) | −0.009 (−0.065 to 0.047) | 0.753 (FDR 0.753) |
| Number of episodes (Spearman) | 1,414 | −0.004 (−0.057 to 0.049) | 0.883 (FDR 0.883) | 0.023 (−0.030 to 0.076) | 0.390 (FDR 0.753) |
| HAMD-17 item 1, depressed mood | 979 | 0.021 (−0.043 to 0.084) | 0.521 (FDR 0.796) | 0.052 (−0.012 to 0.115) | 0.109 (FDR 0.529) |
| HAMD-17 item 2, feelings of guilt | 978 | 0.027 (−0.036 to 0.090) | 0.399 (FDR 0.705) | 0.068 (0.005 to 0.131) | 0.034 (FDR 0.529) |
| HAMD-17 item 3, suicide | 979 | −0.046 (−0.109 to 0.017) | 0.154 (FDR 0.436) | −0.013 (−0.076 to 0.050) | 0.685 (FDR 0.831) |
| HAMD-17 item 4, early insomnia | 965 | 0.002 (−0.062 to 0.066) | 0.949 (FDR 0.991) | −0.017 (−0.080 to 0.047) | 0.608 (FDR 0.828) |
| HAMD-17 item 5, middle insomnia | 971 | 0.041 (−0.023 to 0.104) | 0.208 (FDR 0.505) | 0.009 (−0.055 to 0.072) | 0.785 (FDR 0.835) |
| HAMD-17 item 6, late insomnia | 973 | −0.019 (−0.082 to 0.045) | 0.562 (FDR 0.796) | 0.022 (−0.041 to 0.086) | 0.492 (FDR 0.828) |
| HAMD-17 item 7, work and activities | 979 | 0.075 (0.012 to 0.138) | 0.020 (FDR 0.112) | 0.056 (−0.007 to 0.119) | 0.081 (FDR 0.529) |
| HAMD-17 item 8, retardation | 979 | 0.081 (0.017 to 0.143) | 0.013 (FDR 0.112) | 0.029 (−0.035 to 0.092) | 0.378 (FDR 0.828) |
| HAMD-17 item 9, agitation | 979 | 0.026 (−0.037 to 0.090) | 0.415 (FDR 0.705) | 0.016 (−0.047 to 0.079) | 0.618 (FDR 0.828) |
| HAMD-17 item 10, psychic anxiety | 979 | 0.051 (−0.012 to 0.114) | 0.111 (FDR 0.379) | −0.009 (−0.072 to 0.054) | 0.777 (FDR 0.835) |
| HAMD-17 item 11, somatic anxiety | 979 | 0.016 (−0.047 to 0.079) | 0.618 (FDR 0.809) | 0.015 (−0.048 to 0.079) | 0.633 (FDR 0.828) |
| HAMD-17 item 12, gastrointestinal somatic symptoms | 973 | 0.028 (−0.035 to 0.092) | 0.381 (FDR 0.705) | 0.050 (−0.014 to 0.113) | 0.124 (FDR 0.529) |
| HAMD-17 item 13, general somatic symptoms | 977 | 0.013 (−0.050 to 0.076) | 0.686 (FDR 0.833) | 0.025 (−0.039 to 0.088) | 0.443 (FDR 0.828) |
| HAMD-17 item 14, genital symptoms | 971 | 0.000 (−0.063 to 0.064) | 0.991 (FDR 0.991) | 0.001 (−0.063 to 0.064) | 0.984 (FDR 0.984) |
| HAMD-17 item 15, hypochondriasis | 979 | 0.076 (0.013 to 0.139) | 0.018 (FDR 0.112) | 0.018 (−0.045 to 0.081) | 0.573 (FDR 0.828) |
| HAMD-17 item 16, loss of weight | 976 | −0.053 (−0.116 to 0.010) | 0.101 (FDR 0.379) | −0.024 (−0.088 to 0.039) | 0.452 (FDR 0.828) |
| HAMD-17 item 17, insight | 975 | 0.009 (−0.054 to 0.073) | 0.770 (FDR 0.872) | 0.046 (−0.018 to 0.109) | 0.157 (FDR 0.534) |

Partial correlations adjusted for age, sex, mean framewise displacement, mean DVARS and site. Pearson correlations unless stated. FDR, Benjamini–Hochberg correction within the family of items or of the two clinical variables (age at onset and number of episodes). The number of episodes counted previous episodes at two sites and was inconsistent with first-episode status at a third. With GSR, recoding the former and excluding the latter gave *r* = 0.004 (*P* = 0.874, *n* = 1,367). The item-based HAMD-17 total was computed in patients with all 17 item scores valid. Five patients had an item-based HAMD-17 total of 0. With GSR, excluding patients with a total of 0 gave *r* = 0.042 (*P* = 0.203, *n* = 937) for the item-based total. The second definition adds the consortium total at four sites without item scores, where the number of items could not be verified. GSR, global signal regression.

**Supplementary Table 5 | All maps of the toolbox in patients with MDD and controls**

| **Map** | **MDD, β (95% CI), with GSR** | ***P*** | **Permutation *P*** | **MDD, β (95% CI), without GSR** | ***P*** | **Permutation *P*** | **Bipolar disorder, β (*P*), with GSR** | **Schizophrenia, β (*P*), with GSR** |
| --- | --- | --- | --- | --- | --- | --- | --- | --- |
| Alzheimer’s disease | 0.263 (0.176 to 0.351) | 3.6 × 10^−9^ | 0.002 | 0.381 (0.298 to 0.464) | 2.0 × 10^−19^ | 0.001 | 0.179 (0.088) | 0.235 (0.027) |
| Bipolar disorder | 0.263 (0.184 to 0.342) | 5.9 × 10^−11^ | 0.005 | −0.042 (−0.120 to 0.036) | 0.292 | 0.001 | 0.188 (0.053) | 0.548 (4.6 × 10^−7^) |
| Frontotemporal dementia | 0.355 (0.263 to 0.447) | 3.6 × 10^−14^ | 0.001 | 0.261 (0.181 to 0.342) | 1.7 × 10^−10^ | 0.001 | 0.135 (0.213) | 0.259 (0.018) |
| Major depressive disorder | 0.257 (0.179 to 0.335) | 8.6 × 10^−11^ | 0.013 | 0.253 (0.174 to 0.333) | 4.1 × 10^−10^ | 0.001 | 0.253 (0.011) | 0.436 (4.8 × 10^−5^) |
| Parkinson’s disease | 0.330 (0.252 to 0.407) | 6.7 × 10^−17^ | 0.002 | 0.270 (0.191 to 0.350) | 2.6 × 10^−11^ | 0.001 | 0.198 (0.041) | 0.329 (0.001) |
| Schizophrenia | 0.215 (0.137 to 0.293) | 7.3 × 10^−8^ | 0.027 | 0.238 (0.158 to 0.319) | 6.2 × 10^−9^ | 0.975 | 0.110 (0.250) | 0.647 (5.5 × 10^−9^) |
| Anxiety-related disorders (not in the main analysis) | 0.189 (0.110 to 0.269) | 3.0 × 10^−6^ | 0.005 | 0.274 (0.197 to 0.352) | 4.8 × 10^−12^ | 0.001 | 0.103 (0.287) | 0.323 (0.001) |
| Attention-deficit/hyperactivity disorder (not in the main analysis) | 0.181 (0.102 to 0.260) | 7.6 × 10^−6^ | 0.036 | 0.112 (0.035 to 0.189) | 0.004 | 0.853 | 0.186 (0.059) | 0.311 (0.005) |
| Autism spectrum disorder (not in the main analysis) | 0.314 (0.230 to 0.398) | 2.2 × 10^−13^ | 0.001 | 0.378 (0.292 to 0.464) | 7.9 × 10^−18^ | 0.001 | 0.489 (5.7 × 10^−6^) | 0.545 (7.7 × 10^−7^) |
| Obsessive–compulsive disorder (not in the main analysis) | −0.004 (−0.084 to 0.077) | 0.932 | 0.364 | 0.189 (0.110 to 0.268) | 3.0 × 10^−6^ | 1.000 | −0.248 (0.016) | 0.184 (0.083) |
| Schizoaffective disorder (not in the main analysis) | 0.304 (0.226 to 0.382) | 2.4 × 10^−14^ | 0.002 | 0.305 (0.224 to 0.386) | 1.3 × 10^−13^ | 0.001 | 0.215 (0.028) | 0.584 (7.2 × 10^−8^) |

Exploratory analysis of all eleven maps of the PCS toolbox for the Lausanne atlas in the sample of the primary analysis (1,641 patients with MDD and 1,339 controls, 23 sites), with the primary model and the weight-permutation test (1,000 permutations, one-sided permutation *P*). The six maps of the main analysis are listed first. All permutations use the seed of the test of the other maps (Extended Data Table 2), so the permutation *P* of the MDD map differs from that of the primary test. The last two columns compare each score between patients with bipolar disorder (203 patients and 287 controls, 5 sites) and schizophrenia (310 patients and 167 controls, 3 sites) and controls from the same sites. With GSR, 10, 5 and 10 of the 11 scores had *P* < 0.05 in patients with MDD, bipolar disorder and schizophrenia, and the group’s own score ranked sixth, fifth and first by *z*. Without GSR, 10, 3 and 9 of the 11 scores had *P* < 0.05 in patients with MDD, bipolar disorder and schizophrenia, and the group’s own score ranked seventh, eleventh and seventh by *z*. *P* values are two-sided and not corrected for multiple testing. GSR, global signal regression.

**Supplementary Table 6 | Data sets from which the reference maps were derived**

| **Map** | **Patients, *n*** | **Controls, *n*** | **Data sets, *n*** | **References** |
| --- | --- | --- | --- | --- |
| Major depressive disorder | 884 | 1,605 | 4 | S2–S5 |
| Bipolar disorder | 320 | 1,790 | 5 | S2, S5–S8 |
| Schizophrenia | 532 | 1,882 | 6 | S2, S5–S9 |
| Alzheimer’s disease | 270 | 866 | 4 | S10–S13 |
| Parkinson’s disease | 102 | 125 | 4 | S12, S14, S15 |
| Frontotemporal dementia | 156 | 143 | 2 | S12, S16 |
| Anxiety-related disorders (not in the main analysis) | 366 | 840 | 3 | S2–S4 |
| Attention-deficit/hyperactivity disorder (not in the main analysis) | 1,211 | 1,417 | 4 | S4, S6, S17, S18 |
| Autism spectrum disorder (not in the main analysis) | 1,151 | 2,086 | 4 | S2, S4, S19, S20 |
| Obsessive–compulsive disorder (not in the main analysis) | 98 | 261 | 3 | S4, S21, S22 |
| Schizoaffective disorder (not in the main analysis) | 235 | 812 | 3 | S5, S7, S8 |

Sample sizes and data sets as given in the PCS toolbox (https://github.com/dutchconnectomelab/pcs-toolbox, commit 3320c70b), which asks users of each map to cite these data sets. The MDD map includes the test cohort of the original study (FOR2107, ref. S5). DIRECT contributed to none of the maps. References are listed under Supplementary References.

**Supplementary Table 7 | Partial correlations of five scores with HAMD-17 total and subscales in patients with MDD**

| **Score** | **Measure** | ***n*** | ***r* (95% CI), with GSR** | ***P* (*P*_FDR_)** | ***r* (95% CI), without GSR** | ***P* (*P*_FDR_)** |
| --- | --- | --- | --- | --- | --- | --- |
| PCS_MDD_ | HAMD-17 total | 942 | 0.039 (−0.025 to 0.104) | 0.234 | 0.047 (−0.017 to 0.111) | 0.152 |
| PCS_MDD_ | Bech six-item core subscale | 976 | 0.076 (0.013 to 0.139) | 0.018 (0.075) | 0.062 (−0.001 to 0.125) | 0.054 (0.230) |
| PCS_MDD_ | Anxiety–somatization | 967 | 0.057 (−0.007 to 0.120) | 0.081 (0.135) | 0.037 (−0.026 to 0.101) | 0.249 (0.354) |
| PCS_MDD_ | Retardation | 971 | 0.070 (0.007 to 0.133) | 0.030 (0.075) | 0.055 (−0.009 to 0.118) | 0.092 (0.230) |
| PCS_MDD_ | Cognitive disturbance | 978 | −0.001 (−0.064 to 0.062) | 0.978 (0.978) | 0.035 (−0.029 to 0.098) | 0.283 (0.354) |
| PCS_MDD_ | Sleep disturbance | 961 | 0.002 (−0.062 to 0.066) | 0.946 (0.978) | 0.007 (−0.057 to 0.071) | 0.838 (0.838) |
| Score from the shared map | HAMD-17 total | 942 | 0.108 (0.044 to 0.172) | 0.001 | 0.050 (−0.014 to 0.115) | 0.126 |
| Score from the shared map | Bech six-item core subscale | 976 | 0.139 (0.076 to 0.201) | 1.6 × 10^−5^ (8.2 × 10^−5^) | 0.063 (−0.001 to 0.126) | 0.053 (0.219) |
| Score from the shared map | Anxiety–somatization | 967 | 0.118 (0.055 to 0.180) | 2.7 × 10^−4^ (4.5 × 10^−4^) | 0.039 (−0.024 to 0.103) | 0.227 (0.340) |
| Score from the shared map | Retardation | 971 | 0.133 (0.070 to 0.194) | 4.1 × 10^−5^ (1.0 × 10^−4^) | 0.055 (−0.008 to 0.119) | 0.088 (0.219) |
| Score from the shared map | Cognitive disturbance | 978 | 0.045 (−0.018 to 0.108) | 0.164 (0.205) | 0.035 (−0.028 to 0.099) | 0.272 (0.340) |
| Score from the shared map | Sleep disturbance | 961 | 0.012 (−0.052 to 0.076) | 0.717 (0.717) | 0.010 (−0.054 to 0.074) | 0.758 (0.758) |
| Score from the MDD-residual map | HAMD-17 total | 942 | −0.018 (−0.083 to 0.046) | 0.579 | −0.008 (−0.073 to 0.056) | 0.805 |
| Score from the MDD-residual map | Bech six-item core subscale | 976 | 0.009 (−0.055 to 0.072) | 0.791 (0.939) | 0.020 (−0.044 to 0.083) | 0.544 (0.972) |
| Score from the MDD-residual map | Anxiety–somatization | 967 | −0.002 (−0.066 to 0.061) | 0.939 (0.939) | −0.001 (−0.065 to 0.063) | 0.972 (0.972) |
| Score from the MDD-residual map | Retardation | 971 | 0.005 (−0.059 to 0.069) | 0.876 (0.939) | 0.013 (−0.051 to 0.076) | 0.691 (0.972) |
| Score from the MDD-residual map | Cognitive disturbance | 978 | −0.029 (−0.092 to 0.034) | 0.368 (0.939) | 0.006 (−0.057 to 0.069) | 0.853 (0.972) |
| Score from the MDD-residual map | Sleep disturbance | 961 | −0.005 (−0.069 to 0.059) | 0.887 (0.939) | −0.024 (−0.088 to 0.040) | 0.465 (0.972) |
| PCS_BD_ | HAMD-17 total | 942 | 0.126 (0.062 to 0.189) | 1.2 × 10^−4^ | 0.077 (0.012 to 0.140) | 0.020 |
| PCS_BD_ | Bech six-item core subscale | 976 | 0.143 (0.081 to 0.205) | 8.7 × 10^−6^ (3.6 × 10^−5^) | 0.099 (0.036 to 0.162) | 0.002 (0.005) |
| PCS_BD_ | Anxiety–somatization | 967 | 0.124 (0.061 to 0.186) | 1.3 × 10^−4^ (2.1 × 10^−4^) | 0.055 (−0.009 to 0.118) | 0.093 (0.132) |
| PCS_BD_ | Retardation | 971 | 0.140 (0.077 to 0.202) | 1.4 × 10^−5^ (3.6 × 10^−5^) | 0.107 (0.044 to 0.170) | 9.3 × 10^−4^ (0.005) |
| PCS_BD_ | Cognitive disturbance | 978 | 0.055 (−0.008 to 0.118) | 0.086 (0.108) | 0.052 (−0.011 to 0.115) | 0.105 (0.132) |
| PCS_BD_ | Sleep disturbance | 961 | 0.027 (−0.037 to 0.090) | 0.413 (0.413) | 0.021 (−0.043 to 0.084) | 0.526 (0.526) |
| PCS_SCZ_ | HAMD-17 total | 942 | 0.128 (0.064 to 0.191) | 1.0 × 10^−4^ | 0.078 (0.013 to 0.141) | 0.018 |
| PCS_SCZ_ | Bech six-item core subscale | 976 | 0.137 (0.074 to 0.199) | 2.1 × 10^−5^ (9.4 × 10^−5^) | 0.096 (0.033 to 0.158) | 0.003 (0.009) |
| PCS_SCZ_ | Anxiety–somatization | 967 | 0.133 (0.070 to 0.195) | 3.9 × 10^−5^ (9.4 × 10^−5^) | 0.060 (−0.004 to 0.123) | 0.067 (0.112) |
| PCS_SCZ_ | Retardation | 971 | 0.130 (0.067 to 0.192) | 5.6 × 10^−5^ (9.4 × 10^−5^) | 0.095 (0.031 to 0.157) | 0.004 (0.009) |
| PCS_SCZ_ | Cognitive disturbance | 978 | 0.049 (−0.014 to 0.112) | 0.129 (0.161) | 0.050 (−0.013 to 0.113) | 0.121 (0.151) |
| PCS_SCZ_ | Sleep disturbance | 961 | 0.029 (−0.035 to 0.093) | 0.378 (0.378) | 0.022 (−0.042 to 0.085) | 0.510 (0.510) |

Exploratory analysis in patients with MDD of the primary sample with HAMD-17 item scores (17 sites). Partial Pearson correlations adjusted for age, sex, mean framewise displacement, mean DVARS and site. The shared map is the part of the MDD map predicted across connections by the other five maps of the main analysis, and the MDD-residual map is the remainder (Results). *P*_FDR_, Benjamini–Hochberg correction within each score across the five subscales. With GSR only, the HAMD-17 total correlated more strongly with the score from the shared map than with PCS_MDD_ (Steiger’s test, *z* = −2.34, *P* = 0.019). Without GSR the difference was not significant (*z* = −0.81, *P* = 0.417). GSR, global signal regression.

**Supplementary Table 8 | The MDD map decomposed into network-block means and remainder**

| **Score** | **β (95% CI), with GSR** | ***P*** | **Incremental *R*^2^, %** | **β (95% CI), without GSR** | ***P*** | **Incremental *R*^2^, %** |
| --- | --- | --- | --- | --- | --- | --- |
| Full map | 0.257 (0.179 to 0.335) | 8.6 × 10^−11^ | 1.05 | 0.253 (0.174 to 0.333) | 4.1 × 10^−10^ | 0.97 |
| Network-block means | 0.261 (0.184 to 0.337) | 2.9 × 10^−11^ | 1.11 | 0.251 (0.172 to 0.331) | 6.1 × 10^−10^ | 0.95 |
| Remainder | 0.210 (0.132 to 0.288) | 1.3 × 10^−7^ | 0.69 | 0.102 (0.026 to 0.178) | 0.008 | 0.17 |
| Joint model, network-block means | 0.214 (0.120 to 0.308) | 8.7 × 10^−6^ | 0.49 | 0.241 (0.158 to 0.323) | 1.3 × 10^−8^ | 0.80 |
| Joint model, remainder | 0.082 (−0.014 to 0.178) | 0.095 | 0.07 | 0.036 (−0.044 to 0.116) | 0.376 | 0.02 |
| Network-block means shuffled across blocks, permutation *P* | 0.011 |  |  | 0.285 |  |  |
| Remainder shuffled within blocks, permutation *P* | 0.005 |  |  | 0.079 |  |  |

Exploratory analysis in the sample of the primary analysis (1,641 patients with MDD and 1,339 controls, 23 sites). Each weight of the MDD map was replaced by the mean weight of its block of canonical networks (7 within-network and 21 between-network blocks), and the remainder is the map minus these block means. In the joint model, both scores enter one model and the incremental *R*^2^ is that over the covariates and the other score. Permutation *P* values are one-sided and based on 1,000 permutations. *P* values are two-sided and not corrected for multiple testing. GSR, global signal regression.

### **Members of the DIRECT Consortium**

Members of the DIRECT Consortium as listed in Chen et al. (Sci Bull 70, 2676–2690, 2025): Chao-Gan Yan, Xiao Chen, Li-Ping Cao, Wei Chen, Yu-Qi Cheng, Yi-Ru Fang, Qi-Yong Gong, Wen-Bin Guo, Li Kuang, Bao-Juan Li, Tao Li, Yan-Song Liu, Zhe-Ning Liu, Jian-Ping Lu, Qing-Hua Luo, Hua-Qing Meng, Dai-Hui Peng, Jiang Qiu, Yue-Di Shen, Tian-Mei Si, Yan-Qing Tang, Chuan-Yue Wang, Fei Wang, Hua-Ning Wang, Kai Wang, Xiang Wang, Ying Wang, Xiao-Ping Wu, Chun-Ming Xie, Guang-Rong Xie, Peng Xie, Xiu-Feng Xu, Hong Yang, Jian Yang, Shu-Qiao Yao, Yong-Qiang Yu, Yong-Gui Yuan, Ke-Rang Zhang, Wei Zhang, Zhi-Jun Zhang, Jun-Juan Zhu, Xi-Nian Zuo, Jing-Ping Zhao and Yu-Feng Zang.

### **Supplementary Data 1: analysis plan**

On 14 November 2026, the day of preregistration, the analysis plan and code were stored with SHA-256 checksums. They were not deposited with the registration. Supplementary Data 1 is an English translation of this plan (original in Turkish). Infrastructure details are omitted where marked, and the SHA-256 checksum refers to the original file. SHA-256 of the original plan (analiz_plani.md): 91e5e10b728444922ceadc256578a9df7b371ccecc7c36d762925b86201f4531. SHA-256 of the archive of code and plan (kod_ve_plan.tar.gz): 159bf06fa8ed18884b5f0f01f6bd9b20ed5e10eeeafdfda2fb901ce790beb145.
