## Supplementary Data 1 (analysis plan) for "Connectome-wide dysconnectivity signature generalizes across populations but is not specific to major depressive disorder"

Supplementary Data 1. English translation of the analysis plan in the version of 14 November 2026, the day of preregistration (original in Turkish, SHA-256 of the original file: 91e5e10b728444922ceadc256578a9df7b371ccecc7c36d762925b86201f4531). Infrastructure details (server names, file paths and account names) and three internal workflow notes are omitted where marked. The translation is otherwise complete. No content was added or changed.

### Polyconnectomic score study on DIRECT Phase II: analysis plan

Version 0.6 · 14 November 2026 · [internal note omitted]

**Version notes** - 0.6 (14 November 2026): The code and the plan underwent an independent audit, and the findings were verified from the source code and corrected (Section 10, audit record). The permutation test was defined as one-sided (upper tail). The edge handling of the filter and the subject-level motion means were made identical to CATO. The DVARS covariate was defined as a percentage of the signal level (deviation from the original study). A pipeline in which the regressors are also filtered was added to the sensitivity analyses. The consortium quality list became mandatory in the analysis script. An exclusion rule was added for subjects whose diagnosis does not match the identifier code. In group comparisons, covariate adjustment is made from the model that includes the group term. Correction families were defined in Layer 4. The hypotheses were written with their directions (H1–H5). Leave-one-site-out validation was made to run independently of SRPBS. Decisions: the preregistration will be made on OSF under embargo, the authors of the original study will not be contacted, the SRPBS stage was postponed. Imaging or phenotype data were not examined. - 0.5 (14 November 2026): The permutation test was added to the transfer criterion as a second condition (decision). The TRUBA environment was set up and verified. The file lists of the archives were read (contents not opened): the file layout, subject counts and group counts per site were learned. An atlas test was performed with the CATO classifier. The analysis code was written and tested with synthetic data. The method of deriving weights for the sample-size curve was determined. In the sensitivity analyses, site-clustered GEE was specified instead of a mixed model with a random site effect, because the Python environment used has no reliable implementation of mixed logistic regression. Imaging or phenotype data were not examined. - 0.4 (14 November 2026): The supplementary file of the original study, the peer review correspondence and the source code of CATO were read. The image processing rules were made identical to the original study (motion criterion, scrubbing rule, regressors, filter). The R² measure was changed to McFadden. Side-by-side reporting of all analyses with and without GSR was added. Imaging or phenotype data were not examined. - 0.3 (13 November 2026): Atlas matching was verified locally (Section 10, Verification records). Ordering the regions by name was added as a rule. A spatial test with the CATO classifier was added as a TRUBA step. Imaging or phenotype data were not examined. - 0.2 (13 November 2026): The primary summary statistics were decided: the toolbox’s ready-made MDD file. Decision made before the data were examined. - 0.1 (13 November 2026): First draft.

This document was written before the data were examined. The archives were downloaded to TRUBA but not opened, and the password has not yet arrived. Only the file list of the archives was read (file names are unencrypted). The phenotype file was not seen. Every unverified assumption was marked “To be confirmed when the archive is opened” or “To be confirmed when the phenotype file arrives”. The plan is frozen with a dated version before the first data file is opened. Every subsequent change is recorded in the version notes with its rationale.

#### 1. Questions and outcome measures

Original study: Gruber, Libedinsky et al., Nature Mental Health 2026 (doi:10.1038/s44220-026-00747-w). It tested the MDD connectivity pattern derived from the Japanese SRPBS cohort in the German MACS cohort.

| No | Question | Type |
| --- | --- | --- |
| S1 | Does the MDD connectivity pattern derived from independent cohorts distinguish MDD patients from controls in a Chinese sample? | Confirmatory, primary |
| S2 | Does the pattern derived from DIRECT transfer to a Japanese sample (SRPBS)? Does transfer performance change as the discovery sample grows? | Confirmatory and descriptive |
| S3 | Does PCS differ in first-episode drug-naive patients compared with controls? Is it associated with current severity (HAMD-17) and course variables? | Secondary |
| S4 | Does PCS_MDD differ in BD and SCZ patients from that in MDD patients? | Secondary |

**Primary outcome measure (single test):** the association of PCS_MDD with diagnosis (MDD, HC) in DIRECT. PCS coefficient in logistic regression, two-sided α = 0.05.

**Comparison values in the original study (MACS):** β = 0.283 (95% CI 0.174–0.392), z = 5.09, incremental McFadden R² = 1.3%. BDI r = 0.09. HAMD r = 0.07, P = 0.056.

**Comparison values from the supplementary file:**

| Measure | Value |
| --- | --- |
| AUC, covariates only (MACS) | 0.678 |
| AUC, covariates and PCS (MACS) | 0.69 |
| Distribution of z when the weights are permuted (1,000 repetitions) | mean 0.28, 95% range −2.6 to 3.2 |
| PCS coefficient with network means in the model | β = 0.248, z = 3.95 |
| Split-half comparison within SRPBS | AUC from 0.80 to 0.83, incremental R² = 3.5% |

**Hypotheses (14 November 2026).** The directions were written in advance. All tests are two-sided.

| No | Hypothesis | Question | Test |
| --- | --- | --- | --- |
| H1 (primary) | PCS_MDD is higher in MDD patients than in controls | S1 | Layer 1, two-condition criterion |
| H2 | The difference is also present in first-episode, drug-naive patients | S3 | Layer 3, stage and medication groups |
| H3 | In patients, PCS_MDD is positively associated with HAMD-17 total | S3 | Layer 3, partial correlation |
| H4 | Weights derived within DIRECT distinguish patients from controls in a site not included in the derivation | S2 | Layer 2, leave-one-site-out validation |
| H5 | PCS_BD is higher in BD patients and PCS_SCZ is higher in SCZ patients than in controls | S4 | Layer 4, diagonal of the cross-table |

H2–H5 are secondary and do not change the conclusion about H1. If a required variable is absent from the phenotype file or a group has fewer than 50 people, that hypothesis is not tested and this is reported. Analyses other than these (HAMD items, anxiety, course, severity strata, direct comparison of patient groups, negative controls, sample-size curve) are exploratory.

#### 2. Data sources

| Source | Content | Role in this study | Access |
| --- | --- | --- | --- |
| DIRECT Phase II | 1,660 MDD, 1,341 HC (23 cohorts), 205 BD, 314 SCZ. fsaverage5 vertex time series | Target for S1, S3, S4. Discovery for S2 | Science Data Bank, password after a signed agreement |
| PCS toolbox summary statistics | MDD: 884 patients, 1,605 controls, 4 datasets (SRPBS, BANDA, HBN, FOR2107). BD: 320 patients, 5 datasets. SCZ: 532 patients, 6 datasets | Weights for S1 and S4 | GitHub, open, CC BY-NC 4.0 |
| SRPBS (open release) | 1,410 participants, 11 sites, raw T1 and rs-fMRI, 75.4 GB | Target for S2. Derivation of SRPBS-specific summary statistics | Registration form, automatic approval |

DIRECT is not part of any of the four MDD datasets in the toolbox.

**The subject counts in the archive are 5 higher than in the publications.** The file list contains 3,525 subjects: 1,660 MDD, 1,344 HC, 207 BD, 314 SCZ (group inferred from the code in the identifier). The publications state 3,520 (1,341 HC, 205 BD). The difference will be clarified when the phenotype file arrives.

**DIRECT files to be downloaded:**

| File | Size | To be downloaded |
| --- | --- | --- |
| FunSurfW_RP.zip | 53.40 GB | Yes |
| NuisanceRegressionCovs.zip | 524.34 MB | Yes |
| Cfg_ForSmooth.mat | 13.90 KB | Yes |
| DIRECT_II_Results.zip | 111.67 GB | No (later if needed) |
| FunVoluW_RP.zip | 1.63 TB | No. The summary statistics are cortical only |

#### 3. Access and permission steps

1. **DIRECT data use agreement.** The PI signs, and the scanned copy goes to the consortium’s contact address. The password and the phenotype file come with the reply. In the same e-mail, the topic of the study is stated in one sentence and the consortium is asked whether there is an overlapping project.
2. **Obligations of the agreement.** “DIRECT Consortium” appears in the author list. A progress report is sent at the end of each year. Chen 2025 and (because BD or SCZ data are used) Wang 2026 are cited. The data are not given to third parties.
3. **SRPBS registration.** Registration via bicr-resource.atr.jp/srpbsopen. The data may not be used for commercial purposes or redistributed. The acknowledgement text is used verbatim.
4. **FreeSurfer licence.** Free licence file for fMRIPrep (Stage A4 only).
5. **Licence question.** The DIRECT licence is CC BY-NC-ND 4.0. The consortium is asked whether the summary statistics to be derived from DIRECT (Cohen’s *d* per connection) may be shared with the publication.

#### 4. Computing environment: TRUBA

All of the following was verified on TRUBA on 14 November 2026.

##### Connection and directory

- [infrastructure details omitted]
- Project directory: [infrastructure details omitted], accessible only to the account holder (chmod 700).
- The login server has outbound internet access.

```
direct_pcs/
  code/            analysis modules (pcs/), numbered scripts, TRUBA scripts (truba/)
  tests/           65 tests
  config/          phenotype column mapping
  env/             Python environment (venv) and pinned version list
  external/        PCS toolbox (commit 3320c70)
  derivatives/     atlas maps, archive structure tables, connectivity matrices
  raw_direct/      downloaded archives and their extracted versions
  logs/
  sonuclar/        analysis outputs
```

The local project folder is the master copy of the code and is synchronized to TRUBA with rsync. Raw data reside only on TRUBA.

##### Data security

The DIRECT agreement and the SRPBS terms prohibit giving the data to third parties. The project directory is accessible only to the account holder, and no copy is placed in a shared area. The phenotype file and the signed agreement are not placed under version control.

##### Software

| Component | Version |
| --- | --- |
| Python | 3.9.18 (system), virtual environment env/venv |
| numpy, scipy, pandas | 1.26.4, 1.13.1, 2.2.3 |
| statsmodels, scikit-learn, nibabel | 0.14.4, 1.5.2, 5.3.2 |
| PCS toolbox | commit 3320c70 (9 October 2025) |
| FreeSurfer | 7.3.2 (inside the fmriprep-24.1.1 image, used only for the atlas test) |
| Apptainer | 1.3.3 |
| Archive extraction | 7z [infrastructure details omitted] |

R was not needed: the meta-analysis and the dependent correlation test were written in Python and compared with independent implementations (Section 10). MATLAB and DPABISurf are not needed.

##### Workflow

- [infrastructure details omitted]. Per-subject operations run as job arrays of 50 chunks.
- Existing output is not regenerated, and an interrupted array can be resubmitted. A separate file is written for a subject that fails, and the array does not stop.
- In every step involving randomness, the seed is fixed (20261114).
- Step-by-step commands: CALISTIR.md.

##### Code map

| Plan section | File |
| --- | --- |
| Atlas matching (Section 5) | code/01_atlas_eslestirme.py, code/01b_ek_atlaslar.py, code/01c_ag_atamasi.py, code/truba/atlas_cato_gcs.sh |
| Image processing rules (Section 5) | code/pcs/goruntu.py |
| Reading from the archive | code/pcs/direct_io.py, code/02_baglanti_matrisi.py |
| Exclusion rules, flow counts (Section 9) | code/03_birlestir.py |
| PCS computation (Section 6) | code/pcs/skor.py |
| Statistical models (Section 7) | code/pcs/istatistik.py |
| Layers 1, 3, 4 and sensitivity analyses (Section 8) | code/pcs/katmanlar.py, code/04_analiz.py, code/truba/is_duyarlilik.slurm |
| Layer 2 | code/pcs/agirlik.py. Leave-one-site-out validation in code/04_analiz.py, SRPBS part in code/05_katman2.py |
| Synthetic data | code/pcs/sentetik.py |

##### Resource estimate (rough, to be measured in the pilot)

| Job | Estimate |
| --- | --- |
| DIRECT: nuisance regression, filtering, parcellation in 3,525 subjects | Under 100 core-hours |
| Statistics, permutation, subsampling | Under 100 core-hours |
| SRPBS: fMRIPrep, at most 1,410 subjects | 30,000–60,000 core-hours |

Almost all of the computational load comes from reprocessing SRPBS. SRPBS is therefore a separate stage (A4), and the DIRECT analyses proceed independently of it. fMRIPrep 24.1.1 and 25.1.1 images are available on TRUBA, but 20.2.1, which DIRECT used, is not. If A4 is approved, which version will be used is decided separately.

#### 5. Image processing: from time series to connectivity matrix

The DIRECT data have been processed by the consortium with DPABISurf: the first 10 time points discarded, fMRIPrep 20.2.1, FreeSurfer 6.0.1, fsaverage5 surface.

The summary statistics in the original study and in the toolbox were produced with CATO. The rules below were taken from the source code of CATO 3.2.2 (reconstruction_functional_network.m, compute_motion_metrics.m) and are applied in order.

| Order | Step | Rule | Relation to the original study |
| --- | --- | --- | --- |
| 0 | Input | fsaverage5 surface time series | Different: the original study worked in individual anatomical space |
| 1 | Nuisance regression | 6 motion parameters and their first derivatives (12 regressors), white matter, CSF, intercept | Motion part the same. Tissue part different: the CATO default takes left and right white matter separately and the corpus callosum as five parts (8 tissue regressors). DIRECT provides a single white matter signal and a single CSF signal |
| 2 | Global signal | Enters the regression in the primary analysis | Same |
| 3 | Filter | 2nd-order Butterworth, 0.01–0.1 Hz, applied forward and backward. 12 samples of mirror padding are added to both ends, and the initial condition is zero | Same (including edge handling) |
| 4 | Scrubbing | A frame is removed if both FD > 0.25 and DVARS > Q3 + 1.5 × IQR. The preceding frame is also removed. Scrubbing is done after filtering | Same |
| 5 | Parcellation | Cammoun 114 cortical regions (lausanne120 in the toolbox), no smoothing | Same atlas |
| 6 | Connectivity | Pearson *r* between region pairs, no Fisher transformation, 6,441 connections | Same |

**Motion measures:** - **FD:** The sum of the absolute changes in the six motion parameters between two consecutive frames. Rotations are converted to millimetres on a sphere of 50 mm radius (Power definition). The Jenkinson FD in the DIRECT publications is not used, and FD is recalculated from the six parameters. - **DVARS:** The square root of the mean of the squared signal differences between two consecutive frames. Because the threshold is set from the person’s own distribution (Q3 + 1.5 × IQR), the unit is immaterial. - **Subject-level covariates:** mean FD and mean DVARS. Both are computed with the CATO definition: the mean of the frames remaining after scrubbing, excluding the first remaining frame. The supplementary file does not state that the original study used this CATO output as a covariate. It was assumed so here. The mean over all frames is also stored and used in a sensitivity analysis (Section 8). - **Unit of the DVARS covariate:** percentage of the subject’s mean cortical signal level. The raw signal scale varies by scanner, and in data from 23 sites DVARS in raw units is not comparable across sites. A synthetic demonstration is in Section 10. If the signal level is zero or negative, the value is not computed, and this is seen in the pilot.

**Deviations from the original study:** - The input is the fsaverage5 surface, whereas the original study worked in individual anatomical space. - The tissue regressors are a single white matter signal and a single CSF signal (table above, row 1). - The original study computed DVARS from all brain voxels. Here it is computed from cortical vertices. - The DVARS covariate is given as a percentage of the signal level, not in raw units. - The original study excluded no one in the test sample. Here, subjects with less than 4 minutes of data remaining after scrubbing are excluded (Section 9). The number of people affected is reported.

**Two known drawbacks left the same as in the original study:** - Regression is performed with unfiltered regressors, and the filter is applied afterwards. If the data contain slow drift unrelated to motion, the in-band component of the regressors can leak back into the series. The size of the leakage is measured per subject (regresor_payi: the share of variance in the filtered residuals explained by the filtered regressors) and reported. The pipeline in which the data and the regressors are filtered together is a sensitivity analysis (Section 8). - Scrubbing is done after filtering and covers only the preceding frame. The filter spreads a single-frame spike to neighbouring frames. This is written in the Limitations, and the pipeline without scrubbing is a sensitivity analysis.

**Atlas matching:** The region names of the Cammoun parcellation on fsaverage5 are matched with the column names of the summary statistics file in the toolbox (e.g. ctx-lh-fusiform_1). If not all 114 of the 114 regions match, processing stops. This step is performed by code/01_atlas_eslestirme.py, which writes the vertex map under derivatives/atlas/.

**Regions are ordered by name.** The annot file’s own region order differs from the order of the summary statistics file. The connectivity matrix is always built with the order index in the map, and the annot order is not used at any step.

**Spatial test with the CATO classifier (TRUBA):** The original study generated the atlas with CATO’s lausanne120.gcs classifier. The same classifier is applied to fsaverage5 with FreeSurfer mris_ca_label, and the resulting labels are compared with the map here at vertex level. The Dice coefficient per region is reported. If the median Dice is below 0.90, the output of the CATO classifier is used as the primary map. The test was performed on 14 November 2026 (Section 10): median Dice 0.960, the primary map did not change. The map from the CATO classifier is used in a sensitivity analysis.

**Layout learned from the file list (14 November 2026):** - The surface time series are in GIFTI format: FunSurfW/<id>/<id>_task-rest_space-fsaverage5_hemi-{L,R}.func.gii. For 1,491 subjects the name is in this format, and for 2,034 subjects it ends in _bold.func.gii. - The six motion parameters (rp_<id>.txt) and ready-made FD files (Power, Jenkinson, Van Dijk) are present. - The white matter, CSF and global signals are in the regressor archive: ROISignals_<id>.txt. The sets with and without GSR are in separate folders. - The TR information is in TRInfo.tsv.

**To be confirmed when the archive is opened (tested in the pilot, code/truba/is_pilot.sh):** - At which processing stage the surface time series are (nuisance regression and filtering should not have been applied) - The column order in the motion file. The code determines this by comparing with the ready-made FD_Power file, and stops if no order fits - Which signal each column of the ROISignals file is. The code reads this from the key file, and stops if it cannot find it - That the number of time points is the same in the surface, motion and tissue signals. If not, the code stops - That the mean of the surface data is positive (required for the DVARS percentage) - That the TR column in the TRInfo.tsv file can be uniquely identified. If it cannot be identified, or if the value is outside 0.3 to 6 seconds, the code stops - The size of the regressor share

#### 6. PCS computation

For each connection, the individual’s connectivity value is multiplied by the Cohen’s *d* value of that connection, and the mean of the 6,441 products is taken (code/pcs/skor.py). The toolbox’s calculate_PCS function performs the same computation up to a constant factor (36 weights in the file are exactly zero, and the toolbox does not include them in the denominator). Because the score is converted to a z-score, the result is the same, and this is verified in testing.

| Score | Summary statistics | Question in which it is used |
| --- | --- | --- |
| PCS_MDD (primary) | Toolbox, depression, lausanne120, with GSR | S1, S3, S4 |
| PCS_MDD-SRPBS | Derived from SRPBS in this study | S1, secondary (exact counterpart of the original study) |
| PCS_MDD-DIRECT | Derived from DIRECT in this study | S2 |
| PCS_BD, PCS_SCZ | Toolbox, bipolar and schizophrenia | S4 |

**Rationale for the primary score (decided, version 0.2):** The summary statistics in the toolbox are published and fixed. No analyst decision about the weights remains in this study. The primary analysis does not wait for the processing of SRPBS.

**Consequence of this choice:** The primary weights are a meta-analysis of four datasets and include MACS (FOR2107). The original study, by contrast, used weights derived only from SRPBS. Layer 1 is therefore named not an exact replication of the original study but a test of the same method with published weights in a third population. The exact counterpart is given in a secondary analysis with PCS_MDD-SRPBS.

In each model, PCS is converted to a z-score in the sample entering that model. Coefficients are interpreted per 1 standard deviation.

#### 7. Statistical analysis

All tests are two-sided, α = 0.05. The common covariate set is the same as in the original study: age, sex, site (fixed effect), mean FD, mean DVARS.

**Results with and without GSR are given side by side.** The primary analysis is with GSR. In every table, the result without GSR appears in the same row as a second column. One of the reviewers of the original study requested this, and the symptom associations were larger in the analysis without GSR.

##### Layer 1: Transfer to the Chinese sample (S1)

**Primary model:**

diagnosis (MDD, HC) ~ PCS_MDD + age + sex + mean FD + mean DVARS + site

**To be reported:** - PCS coefficient, 95% CI, z, P, odds ratio - Incremental McFadden R² (the difference between the covariate model and the model with covariates and PCS). This is the measure used in the original study. Nagelkerke R² is given in addition - Three separate AUCs: covariates only, covariates and PCS, PCS residualized for covariates alone. In the original study, the first two are 0.678 and 0.69 - Hedges *g* per site and random-effects meta-analysis (I², forest plot)

**Transfer criterion (both conditions together, decision of 14 November 2026):** 1. The coefficient is positive and the parametric P < 0.05. 2. One-sided (upper-tail) empirical P < 0.05 in the permutation test: the observed z must exceed the 95th percentile of the z values of 1,000 scores with the weights permuted across connections. Empirical P = (1 + number of permuted z values greater than or equal to the observed) / 1,001.

If both are met, the pattern is said to have “transferred”. If either is not met, it is said “not transferred”, and which one was not met is stated. The coefficient is compared with the MACS value (β = 0.283) with a z-test. If the parametric P ≥ 0.05, an equivalence test (TOST, bound ±0.14, half of the MACS point estimate) is performed.

**Rationale for the second condition:** If the mean of the weights differs from zero, the score also carries the mean connectivity level. If all connections in patients have shifted slightly in the same direction, the parametric test becomes significant even without a spatial pattern. Permutation preserves the distribution and the mean of the weights and disrupts only their locations. It therefore tests only the information specific to the spatial pattern. The test is one-sided, because the centre of the permuted distribution can shift away from zero, and in that case a comparison of absolute values does not measure whether the observed value exceeds the distribution. A synthetic demonstration is in Section 10. The mean of the toolbox’s MDD weights is −0.007 in the file with GSR and −0.040 in the file without GSR, so this condition is even more important in the analysis without GSR.

**Structure of the pattern (three analyses in the original study):** - *Spatial specificity:* The Cohen’s *d* weights are permuted across connections 1,000 times. The observed z is compared with this distribution, and an empirical P value is given. In the original study, the z value with permuted weights reached up to 3.2. That is, random weights can also exceed the 1.96 threshold. The empirical P is therefore the second condition of the criterion. - *Distributedness:* PCS is recalculated with the top 100%, 50%, 20%, 10%, 5%, 1% and 0.1% of connections by |*d*|. Because the toolbox file contains no P values, percentiles are used instead of the P thresholds in the original study. For comparison with the original study, the top 1,120 connections are also added (the number of connections at the most lenient threshold of the original study). The strictest threshold of the original study is 6 connections, the same number as the top 0.1% slice. - *Beyond network means:* Mean Yeo-7 within-network and between-network connectivity are added to the model. - *Single-connection comparison:* The same model is fitted for each of the 6,441 connections, and the percentile rank of the incremental R² of PCS in this distribution is given.

##### Layer 2: Reverse direction and discovery sample size (S2)

1. **DIRECT summary statistics.** At each site, for each connection, Cohen’s *d* between patients and controls is computed after regression on age, sex, mean FD and mean DVARS (as in the original study, diagnosis is not included in this regression). The site values are combined by random-effects meta-analysis. The toolbox performs the same operation at the dataset level: *d* per dataset, meta-analysis across datasets. Here, because there is a single dataset, site takes the place of dataset.
2. **Test in SRPBS.** PCS_MDD-DIRECT is tested in SRPBS with the Layer 1 model.
3. **Validation within DIRECT (H4).** Each site is left out in turn, summary statistics are derived from the remaining sites, and PCS is computed in the left-out site. The score is tested with the Layer 1 model. This step does not require SRPBS and runs together with Layer 1. If the primary result is negative, it is used in the interpretation: if the within-sample validation is positive, the pipeline carries signal.
4. **Sample-size curve.** Site-stratified subsamples are drawn from DIRECT with MDD counts of 100, 229, 400, 800, 1,200 and all, preserving the ratio of patients to controls (200 repetitions for each size). For the PCS derived from each subsample, the incremental R² in SRPBS is computed. The median and the 2.5–97.5 percentiles are given. The full sample is a single set and is given as a single value without repetition. 229 is the comparison point equal to the number of MDD in SRPBS. In this step, the weights are derived with a single model (site enters the covariates as a fixed effect, the method of the original study). Rationale: in small subsamples, most sites do not retain 10 people per group, and within-site meta-analysis cannot be performed.
5. **Similarity of the patterns.** Connection-level Pearson *r* between the DIRECT, SRPBS and toolbox summary statistics is given descriptively.

The SRPBS raw data are processed with the same fMRIPrep version as DIRECT (20.2.1) and the steps in Section 5.

##### Layer 3: Stage, medication, severity and course (S3)

MDD patients and controls only, DIRECT only.

| Analysis | Model | Multiple comparisons |
| --- | --- | --- |
| Stage and medication (H2) | PCS ~ group + covariates. Groups: HC, first-episode drug-naive, first-episode medicated, recurrent drug-naive, recurrent medicated. Followed by Welch *t* and Hedges *g*. The test of H2 is the comparison of the first-episode drug-naive group with controls | BH-FDR across pairs |
| Current severity (H3) | Partial Pearson correlation between PCS and HAMD-17 total | Single test |
| Prespecified item | PCS with HAMD item 7 (work and activities) | Single test |
| Item level | PCS with 17 HAMD items | 17 tests, BH-FDR |
| Anxiety | PCS with HAMA total | Single test |
| Severity strata | ANCOVA among HAMD-17 ≤ 7, 8–16, 17–23, ≥ 24 and HC | BH-FDR across pairs |
| Course | Partial Spearman correlation between PCS and age at onset and number of episodes | 2 tests, BH-FDR |

**Sample:** The same as Layer 1 (sites with at least 10 participants in both groups).

**Cell size rule:** If a group or stratum has fewer than 50 people, that comparison is not performed and this is reported.

**Adjustment in pairwise comparisons:** The score is adjusted for the covariates and site. The covariate coefficients are taken from the model that also includes the group term. If residualization is done while group is not in the model, the group difference shrinks (Section 10).

**Term:** The HAMD-17 ≤ 7 stratum is referred to as “low current severity”. It is not the equivalent of the SCID-based remission status in the original study and is not named as such.

**About item 7:** In the original study, the only item that passed FDR was BDI “loss of pleasure”. HAMD-17 has no direct equivalent of this. Item 7 is the closest proxy, and this constraint is written in the Limitations.

**Why illness duration is not a separate test:** When age is a covariate, age at onset and illness duration carry the same information with opposite signs. For consistency with the original study, age at onset is reported.

**The HAMD distribution is reported.** The authors of the original study attributed their failure to find a significant association with HAMD to a floor effect: in MACS, about 10% of patients had scored 0 on HAMD (HAMD SD 6.4, BDI SD 10.4). In DIRECT, the mean and standard deviation of HAMD-17 and the proportion of patients scoring 0 are given before the association analysis.

**Power (assuming the effect sizes in the original study and the HAMD coverage in the DIRECT publications):** HAMD total, r = 0.07, n = 1,314: 0.72. Single item, r = 0.12, n = 968, with correction for 17 tests: 0.78.

##### Layer 4: Cross-diagnostic specificity (S4)

**Prerequisite:** The sites from which the BD and SCZ patients come must have at least 10 controls. Sites that do not meet this condition do not enter this layer. If no site meets the condition, the layer is not performed and this is reported.

**Status according to the file list (before quality exclusions):** BD patients come from 5 sites (207 patients, 292 controls at these sites), and SCZ patients from 3 sites (314 patients, 168 controls at these sites). All of these sites also have MDD patients. 180 of the SCZ patients are at a single site. Counts per site: derivatives/arsiv_yapisi/site_grup_sayilari.csv.

1. **Cross-table.** Three scores (PCS_MDD, PCS_BD, PCS_SCZ) by three patient groups (MDD, BD, SCZ). In each cell, the standardized coefficient of the patient–control comparison and its 95% CI. In the diagonal cells (each score in its own diagnosis, H5), the Layer 1 permutation test is also performed.
2. **Direct comparison of the patient groups.** For PCS_MDD, MDD with BD and MDD with SCZ. Only at sites where both groups are present.
3. **Specificity test in the original study.** The correlation between PCS_BD and PCS_SCZ and HAMD-17 total in MDD patients. The difference from the PCS_MDD correlation is tested with Steiger’s test.
4. **Negative control (exploratory).** Alzheimer’s disease, Parkinson’s disease and frontotemporal dementia scores are compared between MDD and controls.

**Correction families:** the cross-table (9 tests), the direct comparisons (2 tests) and the Steiger tests (2 tests) are separate families, and BH-FDR is applied within each. The negative controls are exploratory and are not corrected. In Steiger’s test, the number of covariates is subtracted from the sample size.

#### 8. Sensitivity analyses

The primary model (Layer 1) is repeated with the following changes. Each is reported in a single-row table.

| Change | Rationale |
| --- | --- |
| Without global signal regression (with the toolbox’s summary statistics without GSR) | Sensitivity analysis in the original study. Given side by side in every table |
| Atlas: Desikan-Killiany (68) and Schaefer-400 | Dependence on parcellation |
| Atlas map from the output of the CATO classifier | Dependence on the source of the map |
| Nuisance regression with Friston-24 (DIRECT’s own pipeline) | Dependence on the regressor set |
| Data and regressors filtered together, regression performed afterwards | Dependence on the order of regression and filtering (Section 5) |
| Motion covariates computed from all frames | Dependence on the covariate definition (Section 5) |
| Without scrubbing | Effect of motion handling |
| Excluding subjects with mean Jenkinson FD > 0.2 mm. Subjects with a missing value are retained and their number is reported | Criterion in the DIRECT publications |
| Excluding connectivity outliers (mean positive connectivity outside 3 SD, or more than 1% of connections deviating) | Criterion in the original study |
| Site as a cluster (GEE, exchangeable correlation, robust standard errors) | Dependence on site modelling |
| Removing each site in turn | Influence of a single site |
| Women and men separately | Sensitivity analysis in the original study |
| Medicated and drug-naive patients separately | Sensitivity analysis in the original study |
| Age restricted to 18–65 | MACS age range |
| Years of education as an additional covariate (if the variable is available for at least 80% of the sample) | An education difference between the groups has been reported in DIRECT |

#### 9. Exclusion and decision rules (summary)

| Rule | Threshold |
| --- | --- |
| Failed on the consortium’s quality list (surface, registration, coverage) | Excluded. The analysis script does not run unless the list is supplied |
| Diagnosis in the phenotype file missing or inconsistent with the group code in the identifier | Excluded, number reported |
| Age, sex or site information missing | Excluded |
| Duration remaining after scrubbing | Excluded if below 4 minutes |
| Proportion of valid vertices in an atlas region | Subject excluded if below 50% |
| Site enters the diagnostic comparison | If there are at least 10 participants in both groups |
| Subgroup or stratum is analysed | If at least 50 people |
| Significance | Two-sided α = 0.05. BH-FDR within secondary families |

At each exclusion step, the remaining number is recorded in the flow diagram.

#### 10. Verification and audit

- **Pilot (Stage A1).** The full pipeline is run at a single site (IS003, 60 subjects). Items checked: file format assumptions, TR, signal level, regressor share, mean connectivity with and without GSR, homotopic connectivity being higher than the overall mean. The pilot looks only at file format and quality measures, not at the association with diagnosis.
- **Toolbox check.** The output of calculate_PCS is compared with a hand-written one-line computation in 10 subjects.
- **Label-scrambling test.** It is shown that the primary effect disappears when the region order is deliberately scrambled.
- **Number-checking script.** Before writing, every number in the text is automatically verified against the output tables.
- **Independent rerun.** The primary analysis is rerun from scratch in a clean environment, and the results are confirmed to be the same.

##### Verification records

**14 November 2026, independent audit.** The code and the plan were given to an auditor who had not written the code [internal note omitted]. Each of the auditor’s findings was corrected after being re-verified from the source code and with a numerical example.

| Finding | What was done |
| --- | --- |
| The empirical P was computed two-sided. When the permuted distribution shifted, it could miss a real pattern | Made one-sided (upper tail) |
| The edge handling of the filter differed from CATO (in roughly the first and last 20 frames) | CATO’s padding and initial condition applied exactly |
| The subject-level mean FD and DVARS were taken from all frames | CATO definition primary, all frames as a sensitivity analysis |
| Mean DVARS was in raw signal units | Made a percentage of the signal level |
| Regression is performed before filtering (same as CATO), and if there is slow drift the regressors can leak into the series | Left unchanged, leakage measured per subject, joint filtering as a sensitivity analysis |
| The TR reader could silently accept a wrong column as TR | Stops if the column cannot be uniquely identified |
| The consortium quality list was not supplied in the job scripts | Made mandatory |
| In ANCOVA, the degrees of freedom were wrong when a group was at a single site | Taken from the rank difference |
| Pairwise comparison and site meta-analysis residualized while group was not in the model (the difference shrank) | Covariate coefficients taken from the model with the group term |
| In the course analysis, the FDR result came out empty if one variable was missing | Corrected |
| Sex assumed coding as 1 and 0, and an unmapped code passed silently | Stops if there is an unmapped value |
| Subjects with a missing Jenkinson FD value were excluded | Retained, number reported |
| The homotopic check in the pilot script used the wrong region pairs | Pairs built from region names |
| In Steiger’s test, the number of covariates was not subtracted | Subtracted |
| The script that produces the network assignment column was not in the repository | code/01c_ag_atamasi.py written, reproduced the old table 114 / 114 |

Topics in which the auditor saw no problem: order of the connectivity and weight vectors, sign, matching of the files with and without GSR, z-score, site filter, R² measures, Hedges *g* and its variance, meta-analysis, equivalence test, partial correlation, Steiger and Williams formulas, FDR, absence of leakage in leave-one-site-out and subsampling, FD, quartile indices, scrubbing rule, Butterworth coefficients.

Not verifiable: the effect of these findings on the score in real data (all were demonstrated in synthetic data), and that the original study used the CATO defaults.

**14 November 2026, region order of the weight files (TRUBA).** The region names of the weight files in the complete copy of the toolbox were compared with the region order of the four maps used in the analysis (code/truba/denetle_agirlik_sirasi.py): 4 maps, 6 disorders, with and without GSR, 48 files in total. All 48 are in the same order. The analysis script performs the same check at every run and stops if there is a difference. The 12 lausanne120 files of the partial local copy and of the complete copy are identical at the byte level.

**14 November 2026, synthetic demonstration of the DVARS unit.** 20 sites, no true diagnosis effect, an artefact that is related to diagnosis and visible only in DVARS. With equal site scales, the false-positive rate is 0.10. When the logarithmic standard deviation of the site scale is 0.5, it is 0.25 in raw units, and at 1.0 it is 0.66. With DVARS scaled to the signal level, 0.09 and 0.04.

**14 November 2026, analysis code and tests.** All 65 of the 65 tests passed locally (Python 3.13) and on a TRUBA compute node (Python 3.9). None of the tests uses real data.

| Tested | How |
| --- | --- |
| FD, DVARS, scrubbing rule | With hand-computed examples |
| Regression and filter | Orthogonality of the residuals to the regressors, with in-band and out-of-band sinusoids. The filter is identical to a line-by-line counterpart of the CATO code |
| Motion covariates | CATO definition identical to hand computation. DVARS percentage independent of signal scale |
| Permutation test | With a shifted distribution, the one-sided P is correct and the old two-sided computation is wrong |
| Taking the region mean before or after regression and filtering | Both routes give the same result |
| PCS computation | Identical to the toolbox’s own function (apart from a constant factor) |
| McFadden and Nagelkerke R², FDR, ANCOVA, Welch | Identical to statsmodels and scipy |
| Random-effects meta-analysis | Identical to statsmodels combine_effects |
| Partial correlation | Identical to the t value in regression |
| Dependent correlation test (Steiger) | False-positive rate between 3.5% and 6.5% in a simulation with 3,000 repetitions |
| False-positive rate of the primary model | Between 2% and 9% in 300 synthetic samples without a disease pattern |
| Leave-one-site-out | Produces no spurious effect when there is no pattern. Deriving and testing in the same sample does |
| Reading and scripts | End to end with fake files written in the archive layout |
| Region order error | When the order is scrambled, the effect disappears and the criterion says “not transferred” |

**14 November 2026, synthetic demonstration of the permutation condition.** Synthetic data with no disease pattern, but with all connections shifted by the same amount in patients (n = 1,200, mean of the weights −0.047):

| Shift per connection (standard deviation) | Parametric z | Permuted z, 95% range | Empirical P (one-sided) | Criterion |
| --- | --- | --- | --- | --- |
| 0.005 | 2.84 | 0.85 to 3.95 | 0.289 | Not transferred |
| 0.010 | 5.53 | 2.98 to 6.62 | 0.202 | Not transferred |
| 0.020 | 10.18 | 6.72 to 11.34 | 0.161 | Not transferred |

A pattern-free shift of one percent of a standard deviation per connection produces z = 5.5 in the parametric test. A single-condition criterion would have counted this as transfer. The table was reproduced in version 0.6 with the one-sided test (1,000 permutations).

The reverse situation was also tested: a real pattern is present, and in patients there is a pattern-free shift in the opposite direction (weights without GSR, n = 1,200). Parametric z = 1.99, mean of the permuted z values −2.85, 95th percentile −1.43. The one-sided empirical P = 0.001, and the criterion says “transferred”. The old two-sided computation gave P = 0.854 here.

**14 November 2026, synthetic observation for Layer 2.** Weights derived from a sample align with the dominant axes of shared inter-individual variability. When these axes were strong, the same real effect was not found in the leave-one-site-out analysis (z = 0.58), and when they were weak, it was found (z = 6.58). In Layer 2, a failure of the weights derived from DIRECT to transfer to SRPBS is therefore not interpreted as “no pattern”.

**14 November 2026, atlas test with the CATO classifier (TRUBA, FreeSurfer 7.3.2).** CATO’s lausanne120.gcs classifier was applied to fsaverage5 and compared with the primary map.

| Measure | Value |
| --- | --- |
| Vertex-level agreement | 17,743 / 18,580 (95.5%) |
| Dice per region, median | 0.960 |
| Dice per region, lowest | 0.860 (left isthmus cingulate) |
| Regions with Dice below 0.90 | 2 / 114 |
| Regions whose majority falls into another region | 0 / 114 |

The subdivision numbers correspond to the same cortical parcels in the two maps. The question left open in version 0.3 was closed. Details: derivatives/atlas/cato_gcs/dice_tablosu.csv.

**14 November 2026, sensitivity atlases.** fsaverage5 maps were produced for Desikan-Killiany (68 regions) and Schaefer-400 and matched by name with the weight files of the toolbox: 68 / 68 and 400 / 400 regions. The smallest regions have 18 and 20 vertices. Tables: derivatives/atlas/ek_atlaslar/.

**14 November 2026, network assignment.** Each region was assigned a Yeo-7 network by majority vote of the region’s vertices. In 26 of the 114 regions the majority proportion is below 0.5, because anatomical regions cut across network boundaries. 1,026 within-network and 5,415 between-network connections.

**14 November 2026, file lists of the archives.** The file lists of the surface and regressor archives were read with HTTP range requests (code/truba/uzak_zip_listesi.py). Without downloading or opening the contents, only the file names and sizes were retrieved. The findings were incorporated into Sections 2, 5 and 7. Tables: derivatives/arsiv_yapisi/.

**14 November 2026, observation on the weight files.** In the toolbox’s lausanne120 files with GSR, the MDD weights are correlated with the BD weights at r = 0.22 and with the SCZ weights at r = 0.28. The original study reported 0.47 and 0.52 for the weights it derived from SRPBS alone. In SRPBS, the three patient groups are compared with the same control group, and this shared control group may have raised the correlation. This is taken into account when interpreting Layer 4.

**14 November 2026, supplementary file, reviewer file and CATO code of the original study.** Read: the supplementary file (20 pages), the reviewer reports and author responses (28 pages), and compute_motion_metrics.m, reconstruction_functional_network.m and config_functional_default.json from the CATO repository.

| Open point | Found | Source |
| --- | --- | --- |
| R² measure | McFadden | Legend of Supplementary Fig. 5 |
| FD definition | Sum of the absolute changes in the six parameters, rotations with a 50 mm radius | CATO code |
| DVARS threshold “1.5” | Not an absolute threshold, Q3 + 1.5 × IQR | CATO code |
| Scrubbing rule | If both criteria are exceeded, together with the preceding frame | CATO code |
| Regressors | 6 motion parameters and their derivatives, white matter, CSF, corpus callosum | CATO code |
| Filter | 2nd-order Butterworth, forward and backward | CATO code |
| Fisher transformation | None | CATO code |
| Number of permutations | 1,000 | Supplement 2 |
| Connection counts at the intermediate thresholds | Not given (only 1,120 and 6) | Main text |
| HAMD version | Not given | Supplementary file, reviewer file |
| Difference between 1,685 in the flow diagram and 1,616 in the table | Not explained | Supplementary file |

**Analyses in the original study that cannot be or are not performed here:** SCID-based remission groups, number of hospitalizations, stratification by comorbidity (added if the variable exists in the phenotype file), canonical correlation analysis.

**Lessons for this study from the reviewer file:** - Two of the three reviewers wrote that the effect sizes were small and that the clinical implications were overstated. The Discussion and the Abstract are built accordingly. - One reviewer asked for a within-study comparison. In this plan, the within-DIRECT leave-one-site-out analysis is its counterpart. - One reviewer asked for a demonstration that PCS carries information beyond the network means. It is in the plan. - One reviewer wrote that a discovery sample made up of acute patients could turn the score into a state marker. DIRECT also consists mostly of acute patients. This is written when interpreting the weights derived from DIRECT in Layer 2.

**13 November 2026, atlas matching (local, code/01_atlas_eslestirme.py).** Three sources were compared: the toolbox’s MDD summary statistics file (lausanne120, with GSR), the region list and colour table of the CATO lausanne120 template, and the fsaverage5 annot files of the Cammoun 2012 atlas (netneurotools 0.3.0).

| Check | Result |
| --- | --- |
| Summary statistics file is 114 × 114, row and column names identical | Passed |
| Order of the CATO region list identical to the summary statistics file | Passed (114 / 114) |
| Annot region names the same set as those in the summary statistics file | Passed (114 / 114) |
| Annot colour table identical to the CATO colour table | Passed (114 / 114) |
| At least 10 vertices in each region | Passed (minimum 17, median 155, maximum 382) |
| Each subdivision within its Desikan-Killiany parent region | Passed (lowest proportion 0.992) |
| Written map consistent with the table | Passed |

The number of vertices covered by the atlas is 18,544 / 20,484. Had the annot file’s own order been used, 108 of the 114 regions would have fallen into the wrong position.

**What this record does not show:** It was not directly tested that the subdivision numbers (e.g. fusiform_1 and fusiform_2) correspond to the same cortical parcel as in the original study. The names and the colour table are the same, but only the CATO classifier test in Section 5 shows that the boundaries are the same.

#### 11. Stages

| Stage | Content | Dependency |
| --- | --- | --- |
| A0 | Signing of the agreement, SRPBS registration, TRUBA checks, freezing of the plan | None |
| A1 | DIRECT download, resolving the archive structure, pilot | A0 |
| A2 | Layer 1 and sensitivity analyses | A1 |
| A3 | Layer 3 and Layer 4 | A1, phenotype file |
| A4 | Processing of SRPBS, Layer 2, PCS_MDD-SRPBS | A0, core-hour quota |
| A5 | Number check, figures, writing | A2–A4 |

A2 and A3 require no additional data. A4 carries almost all of the computational load and proceeds independently of the others.

**Status (14 November 2026):** In A0, the TRUBA checks are complete, and the agreement form was signed and sent to the consortium, with a reply awaited. The plan is frozen by preregistration (Section 13), before the archive is opened. In A1, the download is finished (the MD5 checksums of the three files matched), the archive layout was resolved from the file list, and the pilot is awaiting the password. The code for A2 and A3 was written, passed the independent audit and was tested with synthetic data. A4 was postponed.

The result of Layer 1 is reported whatever it is, and A3 and A4 are continued.

#### 12. Points to be confirmed when the phenotype file arrives

- In how many patients the HAMD-17 total and item scores are available
- The sizes of the HAMD-17 strata, especially ≤ 7
- The coding and cell sizes of the first-episode, recurrent and medication variables
- The coverage of the number of episodes and age at onset
- That the group code in the identifier (1 MDD, 2 HC, 3 BD, 4 SCZ) matches the diagnosis in the phenotype file. The site distribution was learned from the file list
- Whether clinical scales are available for BD and SCZ patients
- Who the 5 extra subjects in the archive (3 HC, 2 BD) are
- Whether comorbidity and medication class variables are available
- Whether the eyes were open or closed during scanning at the sites (open in SRPBS, closed in MACS)
- The format of the consortium’s quality control list. The surface archive contains a file named RealignParameter/ExcludeSubjectsAccordingToMaxHeadMotion.txt, whose content is read in the pilot

These points are confirmed by looking only at cell counts, without looking at their associations with PCS.

#### 13. Decisions

No points awaiting a decision remain.

| Date | Decision |
| --- | --- |
| 13 November 2026 | The primary summary statistics are the toolbox’s ready-made MDD file (depression, lausanne120, with GSR). Weights derived from SRPBS are a secondary analysis |
| 14 November 2026 | The transfer criterion has two conditions: parametric P < 0.05 and one-sided empirical P < 0.05 in the permutation test |
| 14 November 2026 | Mehmet Akif Şakiroğlu signed the agreement. “DIRECT Consortium” enters the author list |
| 14 November 2026 | The plan is registered on OSF as an embargoed preregistration, before the archive is opened. Short text: on_kayit_taslagi.md. [internal note omitted] |
| 14 November 2026 | The authors of the original study will not be contacted |
| 14 November 2026 | The SRPBS stage (A4) was postponed. The decision is made after the main analysis is finished. The code for the PCS_MDD-SRPBS score was not written |
| 14 November 2026 | Hypotheses H1–H5 were written with their directions (Section 1) |
| 14 November 2026 | The DVARS covariate is a percentage of the signal level. The order of regression and filtering remains as in the original study, and joint filtering is a sensitivity analysis |
